# Screening Utility and Short-Form Validation of the CEBRACS among Non-Clinical College Students: An Integrated CFA, Rasch, and ROC Analysis

**DOI:** 10.64898/2026.12.14.26370466

**Authors:** Gail Castañeda, Mi Jung Lee, Jaewon Kang, Sarah Colby, Melissa Olfert, Tracey E. Barnett, Anne E. Mathews

**Author notes:** Corresponding Author: Jaewon Kang, PhD, Department of Occupational Therapy, College of Health and Human Sciences, Colorado State University, 800 Oval Drive, Fort Collins, CO 80523, United States.

## Abstract

This study conducted a multi-stage psychometric evaluation among non-clinical college freshmen across eight U.S. universities (*N* = 750) to assess the screening utility and short-form validation of the Compensatory Eating Behaviors in Response to Alcohol Consumption Scale (CEBRACS) for detecting early-stage weight-conscious drinking (WCD) risk. Expanding on the three-factor structure of Enea et al. (2026), a second-order confirmatory factor analysis (SO-CFA) confirmed a robust hierarchical multidimensional structure (CFI =.99; TLI =.99; RMSEA =.04). Item calibration via the rating scale model (RSM) yielded item difficulty estimates ranging from-1.27 to 1.80 logits, and RSM-adjusted Mantel-Haenszel tests confirmed gender invariance across all subscales. ROC analyses and DeLong tests revealed that CFA-weighted RSM scores yielded equivalent classification accuracy compared to raw sum scores across all subscales and the composite (*ps* >.05; AUCs =.57-.68). Internal cross-validation supported the development and initial validation of the CEBRACS-8 short-form, which achieved identical discriminatory capacity (AUC =.68), excellent consistency (*ω*_t_ =.95), and high classification concordance (*κ_w_* =.84) with the composite. To optimize campus screening, this study developed the Temporal-Progressive Administrative Sequencing (TPAS) and Hierarchical Dual-Cutoff Screening-Triage Protocol (HDSTP) frameworks. Concomitantly, the adaptive item-sequencing of TPAS and sequential triage gating of HDSTP function synergistically to preserve screening sensitivity while mitigating the inflation of false-negative rates driven by floor compression. Together, the validated composite and CEBRACS-8 screening instruments provide a scalable blueprint for automated campus triage, capable of capturing early-stage WCD risk and guiding risk-tailored interventions for the non-clinical college population.

## Introduction

Weight-conscious drinking (WCD) is the strategic use of disordered eating behaviors implemented proactively, concurrently, or reactively to alcohol consumption, intending to amplify its psychoactive effects or mitigate its caloric impact (Castañeda et al., 2020). This phenomenon represents a public health concern affecting an estimated 1.39 million college students nationwide, with 7.5% of the general campus population screening positive for concurrent disordered eating risk and hazardous alcohol use (National Center for Education Statistics, 2022; Wilkinson et al., 2026). This intersection represents a potentiating behavioral dynamic that elevates student susceptibility to alcohol-induced blackouts (Speed et al., 2023) and severe psychological distress (Pérez-Ortiz et al., 2024). Despite these risks, a service gap persists, as 63.6% of students exhibiting co-occurring disordered eating risk and problematic alcohol consumption forego formal supportive services (Wilkinson et al., 2026).

The structural fragmentation of campus healthcare services, specifically the segregation of substance use prevention from mental health infrastructure, further inhibits resource utilization among at-risk students (Substance Abuse and Mental Health Services Administration, 2021). Mirroring this administrative divide, university wellness frameworks have traditionally relied on unidimensional screening metrics that fail to capture the synergistic risk profile of WCD. Addressing these systemic and methodological fragmentation barriers requires a transition toward a unified screening approach. Specifically, the Compensatory Eating Behaviors in Response to Alcohol Consumption Scale (CEBRACS; Rahal et al., 2012) was designed to measure weight-conscious drinking as a singular, integrated phenomenon, capturing the temporal, motivational, and behavioral mechanisms that independent screening tools fail to detect. While the CEBRACS holds potential for identifying early WCD risk to inform timely interventions, administering the instrument within the non-clinical college population introduces a structural measurement paradox. Given that the majority of non-clinical college students do not endorse severe behavioral markers (e.g., extreme dietary restriction or bulimic compensatory behaviors), CEBRACS responses are invariably characterized by a floor effect, wherein a disproportionate number of respondents score at the scale’s minimum aggregate score, resulting in severely restricted variance (Finney & DiStefano, 2013). Nonetheless, this restricted low-end variance represents an epidemiologically valid baseline for a non-clinical cohort rather than an artifact of instrument insensitivity (Rahal et al., 2012).

Under classical test theory (CTT) and confirmatory factor analysis (CFA) frameworks, psychometric evaluation of the CEBRACS within non-clinical samples presents distinct methodological challenges due to this floor-inflated data structure. CTT’s unweighted raw score summation and traditional CFA’s linear continuity assumptions both fail to account for the non-linear distortions introduced by floor effects (Embretson & Reise, 2013; Finney & DiStefano, 2013). This variance restriction artificially deflates reliability parameters and alters factor structures, frequently leading researchers to conclude that the CEBRACS lacks structural stability in non-clinical college cohorts (Choquette et al., 2020; Meinerding et al., 2024). Ultimately, by treating categorical responses as linear metric points and assuming every item contributes identically to WCD, standard linear approaches fail to capture subclinical risk progression at the lower end of the continuum.

To leverage this modeling constraint and preserve CEBRACS screening utility, this transitional boundary can be evaluated by bypassing ordinal raw summation in favor of an item response theory (IRT) framework. Specifically, applying a Rasch rating scale model (RSM) can address lower-bound limitations by transforming CEBRACS’ ordinal items into an interval-scaled logit metric that accounts for non-linear category thresholds (Andrich, 1978). Furthermore, utilizing joint maximum likelihood estimation (JMLE) can render this floor-inflated data mathematically tractable by iteratively handling floor compression without assuming continuous normality (Linacre, 2017). By combining the interval-scaled logit metric with JMLE, this framework can effectively account for lower-bound variance limitations, preserving measurement precision at the lowest end of the WCD spectrum to reliably isolate emerging risk for intervention program implementation.

In order to address these structural and item-level challenges, the primary objective of this study is to evaluate the structural integrity and screening utility of the CEBRACS within a non-clinical college student sample using an IRT modeling framework. To this end, the evaluation adopts the three-factor structure CEBRACS validated by Enea et al. (2026), comprising the Alcohol Effects (AE), Bulimia (BU), and expanded 8-item Dietary Restraint and Exercise (DE) subscale, which subsumes the original Restriction subdomain. However, given this factor structure was examined at a first-order level, the psychometric validity of the broader aggregate score remains unexamined. Consequently, this investigation first seeks to test a hierarchical, second-order factor structure to determine whether sufficient structural justification exists for composite score utilization. Second, the underlying item parameters will be calibrated using an RSM to linearize the floor-inflated distribution and evaluate whether item-level differential item functioning (DIF) reveals gender-based cancellation effects masked by scale-level invariance (Wyse, 2013). Third, a receiver operating characteristic (ROC) analysis will be employed to determine whether this interval-scale linearization yields superior classification accuracy by contrasting CFA-weighted RSM logits against standard raw sum scores when predicting a dual-criterion composite reference standard (CRS). As a secondary objective, a post-hoc psychometric validation will be conducted to derive a short-form capable of mitigating zero-cell constraints and streamlining high-volume campus screening.

## Method

### Participants

Study participants comprised 750 freshmen college students across eight U.S. universities participating in ‘Get Fruved’, an ongoing health promotion cohort study targeting college student eating habits and physical activity. Eligibility criteria included college freshman status, ≥ 18 years of age, reporting daily intakes of < 2 fruit and/or < 3 vegetable servings, and one or more of the following: overweight status, first-generation college student, overweight or obese parent, low socioeconomic status, or racial minority. Students who reported never drinking within the past year were excluded from this sample. Initial psychometric analyses utilized the full baseline sample while subsequent classification analyses were restricted to 678 respondents. This multi-institutional study was approved by each participating university’s institutional review board, all participants completed an informed consent, and the study is registered at Clinicaltrials.gov (NCT02941497).

### Measures

#### WCD

The CEBRACS is a 21-item, self-administered measure that assesses WCD risk with respect to proactive, concurrent, and reactive compensatory behaviors intended to offset alcohol-related calories or enhance its psychoactive effects (Rahal et al., 2012). Items utilize a 5-point Likert scale ranging from 1 (*never*) to 5 (*nearly always*), yielding total scores from 21 to 105, with higher scores indicating elevated WCD risk. In the current sample, internal consistency was robust for the composite (ω_t_ =.92), AE (α =.94), BU (α =.90), and DE (α =.87).

#### Hazardous alcohol use

The Alcohol Use Disorders Identification Test-Consumption (AUDIT-C) was utilized to assess alcohol consumption severity (Bush et al., 1998). Its 3 items capture drinking frequency, typical quantity consumed, and heavy episodic drinking frequency, with each item scored from 0 to 4 points and total scores ranging from 0 to 12. Hazardous drinking status was categorized using college student gender-specific thresholds of ≥ 7 for males and ≥ 5 for females (DeMartini & Carey, 2012). In the current study, the scale demonstrated adequate internal consistency (α =.78).

#### Disordered eating

The Eating Attitudes Test (EAT-26) was used to assess disordered eating risk (Garner et al., 1982). The 26 items evaluate cognitive and behavioral symptoms using a 6-point Likert scale ranging from 1 (*always*) to 6 (*never*), which are re-scored from 0 to 3 for analysis. Total scores range from 0 to 78, with scores ≥ 20 indicative of elevated risk for disordered eating. In the current study, the composite total score demonstrated good internal consistency (α =.86).

#### CRS

A CRS was constructed to operationalize WCD and evaluate CEBRACS binary classification accuracy. To minimize false-positive errors, a dual-criterion intersection rule designated true-positive cases only if respondents simultaneously met the risk thresholds for disordered eating (EAT-26 ≥ 20) and college-validated hazardous drinking (AUDIT-C ≥ 7 for males, ≥ 5 for females). Respondents meeting only one or neither of these independent cutoffs were categorized as negative. The CRS was utilized to compare diagnostic sensitivity, specificity, and area under the curve (AUC) between the raw-score and logit-weighted CEBRACS models.

## Statistical analyses

Structural validity of the hierarchical model was evaluated via a second-order confirmatory factor analysis (SO-CFA) to justify CEBRACS composite score utilization. Separate single-factor CFA models evaluated the unidimensionality of the AE, BU, and DE subscales using the weighted least squares mean and variance-adjusted estimator. Model fit was determined by standard criteria: comparative fit index (CFI) ≥.95, Tucker-Lewis index (TLI) ≥.95, and root mean square error of approximation (RMSEA) ≤.06 (Hu & Bentler, 1999). Local independence was confirmed if residual correlations did not exceed ±.20 (Reeve et al., 2007). Subsequently, separate RSMs were estimated for each subscale using a JMLE algorithm to mitigate severe skewness and zero-cell constraints.

Given independent calibration restricts direct subscale comparisons due to metric-specific logit parameters, a composite raw-score-to-logit conversion table was developed using Rasch true score equating (TSE) via fixed-parameter calibration (Kolen & Brennan, 2004). This sample-invariant approach links the subscales onto a single shared metric. DE served as the TSE baseline anchor due to its superior reliability, item separation, and difficulty range. Metrics for AE and BU were aligned to DE via location shifts relative to each subscale’s RSM midpoint score (Wright & Stone, 1979). Using these parameters, the RSM expected score curve was calculated across a modeled continuum from -7.00 to 7.00 logits to conservatively capture extreme outliers. A grid search optimization algorithm mapped each integer composite score to its corresponding logit value. Standard boundary adjustments (±0.25) were applied to mitigate endpoint asymptotic mapping to infinity (Linacre, 2014), rendering traceable extreme scores to ensure computable baseline descriptive statistics.

Respondents with extreme floor effects were omitted during parameter estimation to prevent calibration bias, but were fully retained during subsequent classification analyses to ensure accurate sample prevalence and screening utility estimates. Scale adequacy criteria included: person and item separation indices ≥ 2.0 and ≥ 3.0, respectively; infit/outfit mean-square (MNSQ) values between 0.5 and 1.5; and conditional standard errors (*SE*) ≤ 0.30 (Linacre, 2014). Internal consistency was evaluated via McDonald’s omega (composite) and Cronbach’s alpha (subscales), with a < 20% cutoff (Lim et al., 2008) for floor effect detection. Gender-based uniform and non-uniform DIF were evaluated using RSM-adjusted Mantel-Haenszel analyses (WCD-severity strata were conditioned on RSM logits), flagged by a *p* <.05 and a test-length adjusted magnitude of |DIF contrast|/test length > 0.43 logits.

Merging the principles of chronological context-grouping (Dillman et al., 2014) with Rasch-based progressive severity sequencing (Andrich, 1978), a temporal-progressive administration sequence (TPAS) was developed to optimize CEBRACS’ scale administration. TPAS concomitantly captured temporal drinking episodes and progressive item difficulty based on TSE logit difficulties, systematically aligning temporally-based item presentation order with behavioral severity.

Prior to ROC modeling, missingness patterns across CRS parameters and gender were evaluated using Little’s missing completely at random (MCAR) test. To evaluate classification stability against missingness bias, two frameworks were analyzed side-by-side: a baseline complete-case analysis (CCA) via listwise deletion, and a pattern-mixture sensitivity analysis. The latter utilized multiple imputation with predictive mean matching (PMM) at the scale-level including all primary metrics and gender. Extreme-case bounds were modeled via a structural mean shift during post-processing (+3 to missing AUDIT-C; +10 to missing EAT-26 scores) to project high severity among non-responders. Point estimates and 95% confidence intervals (CIs) from the pattern-mixture models were pooled using Rubin’s rules (Rubin, 1987). Threshold stability against missingness bias was evaluated via point-estimate alignment and 95% CI overlap due to sample size mismatches preventing DeLong’s testing between CCA and imputed datasets.

ROC analyses evaluated classification accuracy against the dual-criterion CRS. Unweighted raw sum-scores were modeled side-by-side against the CFA-weighted RSM logit scores for each subscale and the composite to isolate the benefit of interval-scale linearization. Differences in discriminative accuracy between the raw-score and weighted-logit AUCs were evaluated via DeLong’s test (DeLong et al., 1988).

The two-tier Hierarchical Dual-Cutoff Screening-Triage Protocol (HDSTP) was developed for triage optimization utilizing sequential assessment logic (Cronbach & Glaser, 1965), a double-threshold design (Kraemer, 1992), and grey zone methodology (Coste & Pouchot, 2003) to execute a three-way routing mechanism at Tier 1. Rather than applying a standard binary cutoff, Tier 1 established ROC-derived lower and upper bounds, optimized via a screening-weighted Youden index (Li et al., 2013) to maximize sensitivity and a standard Youden index (Youden, 1950) to maximize specificity. Respondents scoring at the composite’s minimum score would be classified as negative screens and excluded from further assessment, whereas individuals falling within the borderline score band would bypass initial binary classification and be conditionally routed to Tier 2, where subscale profiling would determine targeted support or an escalation to clinical referral. Respondents meeting or exceeding the upper-bound high-risk threshold at Tier 1 would be transitioned to Tier 2, utilizing subscale profiling to contextualize the subsequent clinical evaluation. Grounded in Bayesian sequential classification testing (Pepe, 2004), this study established a novel sequential rule whereby clinical referral for intermediate-band individuals is conditional upon achieving a positive likelihood ratio (LR^+^) benchmark of > 5.0 (Jaeschke et al., 1994) via the compounded diagnostic weight of the Tier 1 intermediate score band and Tier 2 thresholds. By design, the HDSTP’s sequential framework was structured to maximize the LR^+^, thereby minimizing false negatives at Tier 1 while enforcing high-specificity rule-in at Tier 2. To prevent overfitting from severe class imbalances, the ROC models were internally validated using a 10-fold stratified cross-validation protocol, yielding out-of-sample estimates for the AUC, sensitivity, and specificity based on out-of-fold data.

Conditional post-hoc analyses were planned to evaluate a short-form. If an individual subscale demonstrated classification accuracy statistically equivalent to the composite framework via pairwise curve comparisons, that isolated dimension was selected for threshold optimization. Standalone classification metrics (sensitivity, specificity, positive predictive value [PPV], and negative predictive value [NPV]) were calculated across the selected subscale’s score range using the CCA sample.

Missing data analyses were conducted in R Version 4.3.2 using the naniar (Tierney et al., 2024) and mice packages (van Buuren & Groothuis-Oudshoorn, 2011). Structural validity of the measurement models was evaluated in Mplus Version 8.11 (Muthén & Muthén, 1998-2017). Psychometric modeling, Rasch-equating procedures, and classification analyses were executed via Winsteps Version 3.93.0 (Linacre, 2017), base R, pROC (Robin et al., 2011), and dplyr packages (Wickham et al., 2026), respectively.

## Results

### Descriptive statistics

The freshmen college sample was predominantly female (63.6%), White (71.7%), and campus-hall residents (85.5%; Table 1). The CEBRACS revealed a 54% scale-level floor effect, corresponding item-level descriptives are provided in Table 2. Valid sample sizes varied across screening measures due to “choose not to answer” selections. For AUDIT-C (*n* = 711; *M* = 7.09, *SD* = 2.35), gender-specific cutoffs classified 80.9% (*n* = 575) of the sample as high risk (90.1% female; 63.6% male). For EAT-26 (*n* = 721; *M* = 13.98, *SD* = 8.79), a uniform high-risk threshold classified 10.0% (*n* = 72) as high risk (12.5% female; 4.7% male). CRS classification yielded an overlapping valid sample of 683 (241 males, 442 females), classifying 7.9% (*n* = 59) as high risk (11.5% female; 3.3% male).

**Table 1.** Sample Demographics and Descriptive Statistics (*N* = 750)

| **Variable** | **Extreme total**<br>***n* (%)** | **Missing data**<br>***n* (%)** |  |  |
|---|---|---|---|---|
| *Gender* |  | 6 (.8) |  |  |
| Male | 267 (35.6) |  |  |  |
| Female | 483 (64.4) |  |  |  |
| *Ethnic origin* |  | 6 (.8) |  |  |
| Hispanic or Latino | 152 (20.3) |  |  |  |
| *Race* |  | 21 (2.8) |  |  |
| White | 538 (71.7) |  |  |  |
| Black | 92 (12.3) |  |  |  |
| Asian | 56 (7.5) |  |  |  |
| Multiracial | 36 (4.8) |  |  |  |
| Native American or Pacific Islander | 7 (0.9) |  |  |  |
| *Residence* |  | 9 (1.2) |  |  |
| Campus hall | 641 (85.5) |  |  |  |
| Sorority or fraternity | 10 (1.3) |  |  |  |
| Other college housing | 6 (.8) |  |  |  |
| Off-campus | 87 (11.6) |  |  |  |
| Parent or guardian’s home | 9 (1.2) |  |  |  |
| **Screening Measures** | ***M* (*SD*)** | **Missing data**<br>***n* (%)** | **Males** | **Females** |
| AUDIT-C Total Score<sup>a</sup> | 7.09 (2.35) | 33 (4.4) | 7.91 (2.69) | 6.66 (2.04) |
| EAT-26 Total Score<sup>b</sup> | 13.98 (8.79) | 29 (3.9) | 12.17 (7.33) | 14.88 (9.3) |
| Risk Classifications |  |  |  |  |
| AUDIT-C High Risk, *n* (%)<sup>c</sup> | 575 (80.9) | 39 (5.2) | 157 (63.6) | 418 (90.1) |
| EAT-26 High Risk, *n* (%)<sup>d</sup> | 72 (10.0) | 29 (3.9) | 12 (4.7) | 57 (12.5) |
| CRS Risk, *n* (%)<sup>e,f</sup> | 59 (7.9) | 67 (8.9) | 8 (3.3) | 51 (11.5) |

*Note.* Sample sizes vary across individual screening measures due to "choose not to answer" selections. <sup>a</sup>Valid sample sizes for Alcohol Use Disorders Identification Test-Consumption (AUDIT-C): Full Sample *n* = 711; Males n = 247; Females *n* = 464. <sup>b</sup>Valid sample sizes for Eating Attitudes Test (EAT-26): Full Sample *n* = 721; Males n = 258; Females *n* = 457. <sup>c</sup>AUDIT-C cutoff: Males ≥ 7, Females ≥ 5. <sup>d</sup>EAT-26 cutoff ≥ 20. <sup>e</sup>Composite reference standard (CRS) risk requires meeting both individual thresholds. <sup>f</sup>Valid sample sizes for CRS risk: Full Sample *n* = 683; Males *n* = 241; Females *n* = 442. Column headcounts reflect maximum available data within each stratum. Gender sub-strata counts do not sum to the full sample totals for the EAT-26 due to gender missingness.

**Table 2.**
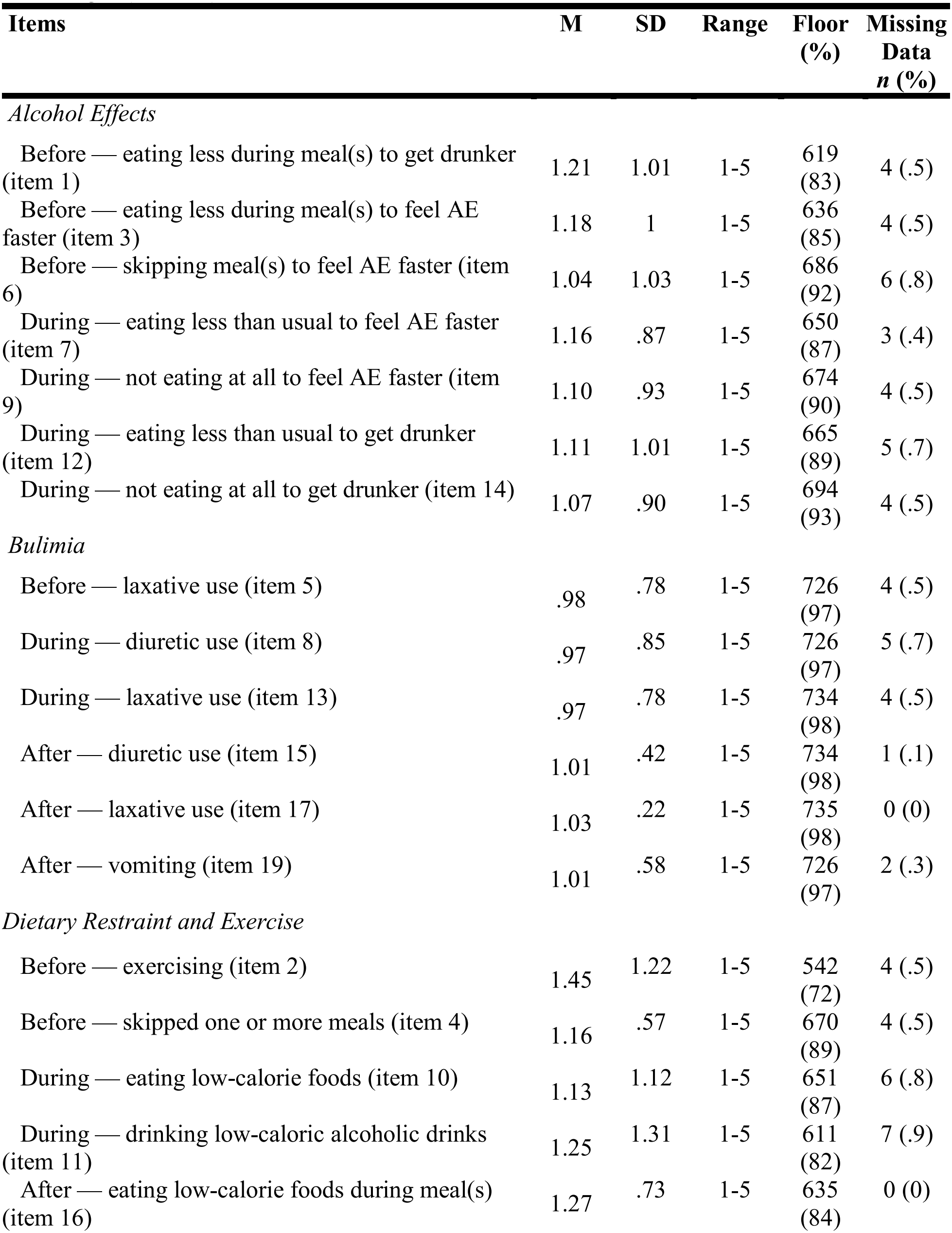
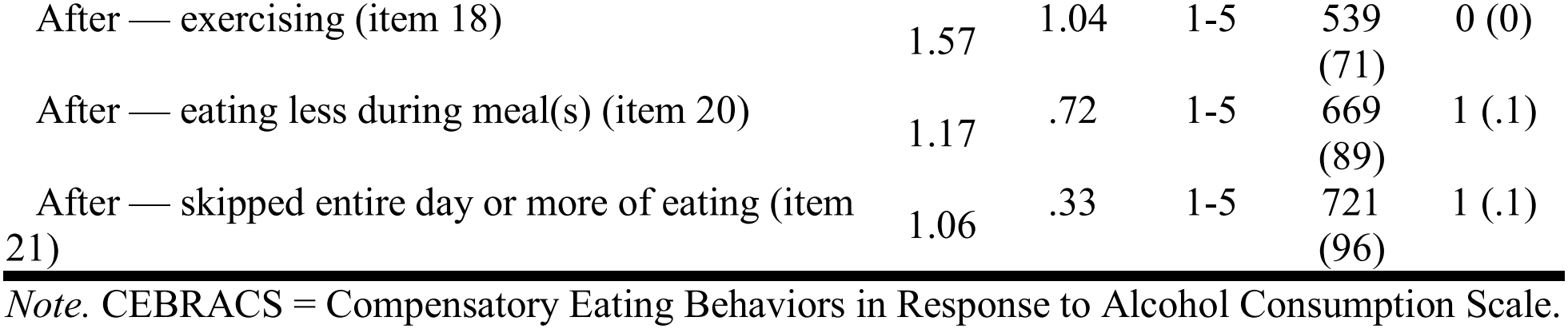
Three-Factor CEBRACS Item-level Means, Standard Deviations, and Floor Effect Percentages (*N* = 750)

| **Items** | **M** | **SD** | **Range** | **Floor (%)** | **Missing Data *n* (%)** |
|---|---|---|---|---|---|
| *Alcohol Effects* |  |  |  |  |  |
| Before — eating less during meal(s) to get drunker (item 1) | 1.21 | 1.01 | 1-5 | 619 (83) | 4 (.5) |
| Before — eating less during meal(s) to feel AE faster (item 3) | 1.18 | 1 | 1-5 | 636 (85) | 4 (.5) |
| Before — skipping meal(s) to feel AE faster (item 6) | 1.04 | 1.03 | 1-5 | 686 (92) | 6 (.8) |
| During — eating less than usual to feel AE faster (item 7) | 1.16 | .87 | 1-5 | 650 (87) | 3 (.4) |
| During — not eating at all to feel AE faster (item 9) | 1.10 | .93 | 1-5 | 674 (90) | 4 (.5) |
| During — eating less than usual to get drunker (item 12) | 1.11 | 1.01 | 1-5 | 665 (89) | 5 (.7) |
| During — not eating at all to get drunker (item 14) | 1.07 | .90 | 1-5 | 694 (93) | 4 (.5) |
| *Bulimia* |  |  |  |  |  |
| Before — laxative use (item 5) | .98 | .78 | 1-5 | 726 (97) | 4 (.5) |
| During — diuretic use (item 8) | .97 | .85 | 1-5 | 726 (97) | 5 (.7) |
| During — laxative use (item 13) | .97 | .78 | 1-5 | 734 (98) | 4 (.5) |
| After — diuretic use (item 15) | 1.01 | .42 | 1-5 | 734 (98) | 1 (.1) |
| After — laxative use (item 17) | 1.03 | .22 | 1-5 | 735 (98) | 0 (0) |
| After — vomiting (item 19) | 1.01 | .58 | 1-5 | 726 (97) | 2 (.3) |
| *Dietary Restraint and Exercise* |  |  |  |  |  |
| Before — exercising (item 2) | 1.45 | 1.22 | 1-5 | 542 (72) | 4 (.5) |
| Before — skipped one or more meals (item 4) | 1.16 | .57 | 1-5 | 670 (89) | 4 (.5) |
| During — eating low-calorie foods (item 10) | 1.13 | 1.12 | 1-5 | 651 (87) | 6 (.8) |
| During — drinking low-caloric alcoholic drinks (item 11) | 1.25 | 1.31 | 1-5 | 611 (82) | 7 (.9) |
| After — eating low-calorie foods during meal(s) (item 16) | 1.27 | .73 | 1-5 | 635 (84) | 0 (0) |
| After — exercising (item 18) | 1.57 | 1.04 | 1-5 | 539 (71) | 0 (0) |
| After — eating less during meal(s) (item 20) | 1.17 | .72 | 1-5 | 669 (89) | 1 (.1) |
| After — skipped entire day or more of eating (item 21) | 1.06 | .33 | 1-5 | 721 (96) | 1 (.1) |

*Note.* CEBRACS = Compensatory Eating Behaviors in Response to Alcohol Consumption Scale.

### RSM

All subscale items demonstrated productive fit, with Infit MNSQ values ranging from 0.58 to 1.48 and Outfit MNSQ values ranging from 0.51 to 1.45 (Supplementary Table S1). Item reliability and separation indices indicated excellent reproducibility for the AE and DE item difficulty hierarchies (item reliability =.95 and .99; item separation = 4.20 and 8.78, respectively). However, modest person separation indices (person reliability =.74 and .61, respectively), indicated these subscales possess sufficient precision to distinguish broad sample strata rather than individual-level stratification. Conversely, separation indices revealed constraints for BU (item reliability =.00; item separation =.00; person reliability =.54), reflecting restricted variance in item endorsement.

Based on the calibrated RSM parameters, TPAS was developed for scale administration sequencing (Supplementary Table S2). TSE equated all parameters onto a shared logit item-mean baseline, enabling progressive sorting by behavioral severity within temporal drinking phases. Item 15 served as the zero-logit reference point, where high-severity compensatory behaviors yielded positive logit values, while more frequently endorsed behaviors yielded negative values.

### DIF

RSM-adjusted Mantel-Haenszel tests were conducted across each subscale to assess gender-based DIF. BU items 8 and 19 exhibited opposing directional effect sizes exceeding the DIF impact threshold across gender, systematically favoring males and females, respectively. Following multiple-comparison adjustments, neither item retained statistical significance, confirming gender invariance across all subscales (Supplementary Table S1).

### Sensitivity analysis

Missing data for the CRS accounted for 8.93% of the total sample (*N* = 750), primarily driven by missingness on the EAT-26, AUDIT-C, or gender variables. Little’s MCAR test was significant (χ² (7) = 14.70, *p* =.04), confirming non-random missingness. Listwise deletion yielded an initial sample of 683 cases. Following synchronization with latent tracking files, isolated item-level predictor missingness reduced the final CCA sample size to 678 cases. To evaluate classification stability against this non-random mechanism, classification thresholds from the CCA cohort were compared against pooled models from a pattern-mixture sensitivity analysis (*m* = 5) utilizing PMM. Extreme risk among non-responders was modeled via a delta-shift framework, adding fixed shifts of +3 and +10 to missing total scores on the AUDIT-C and EAT-26, respectively. The final pooled imputation model yielded a composite AUC of .66, 95% confidence interval (CI) [.59,.73]. Since the CCA AUC fell within this 95% CI, this value demonstrated close parameter alignment with the imputed framework. Model stability against missingness-driven distortion was supported by this metric’s consistency and substantial 95% CI overlap across the composite scale and all three subscales (Supplementary Table S3). Consequently, the CCA model was retained for all primary validation analyses to preserve the sample’s unmanipulated covariance structure.

### Classification and short-form feasibility

CRS prevalence was 8.70% (*n* = 59) within the CCA sample (*n* = 678). DeLong tests revealed no significant differences in classification accuracy between the raw sum-score (Supplementary Table S4) and weighted-logit (Supplementary Table S5) frameworks across any dimension: AE (*p* =.99), BU (*p* =.94), DE (*p* >.99), and composite (*p* =.98). AUC values aligned closely across approaches: AE (.64, 95% CI [.57,.71]), BU (.57–.58, 95% CIs [.52–.53,.62–.63]), DE (.68, 95% CI [.60,.75]), and composite (.68, 95% CIs [.60,.75–.76]). Sensitivity-weighted lower-bound cutoffs preserved sensitivities across frameworks, with specificities shifting by <0.40%. At standard Youden upper-bound cutoffs, logit scaling marginally optimized the composite threshold, increasing sensitivity by 1.7% while maintaining a comparable specificity profile (79.48% vs. 79.65%). Strong specificities across both frameworks maintained high NPVs (≥ 92.52%), peaking at the BU threshold (≥ 95.96%). DeLong’s pairwise comparisons of correlated weighted-logit ROC curves (Figure 1) indicated that the composite AUC achieved greater discriminatory accuracy than the BU AUC (*p* <.01). Conversely, the composite AUC demonstrated no difference compared to the AE AUC (*p* =.12) nor the DE AUC (*p* =.97), establishing statistically equivalent classification performance.

**Figure 1.**
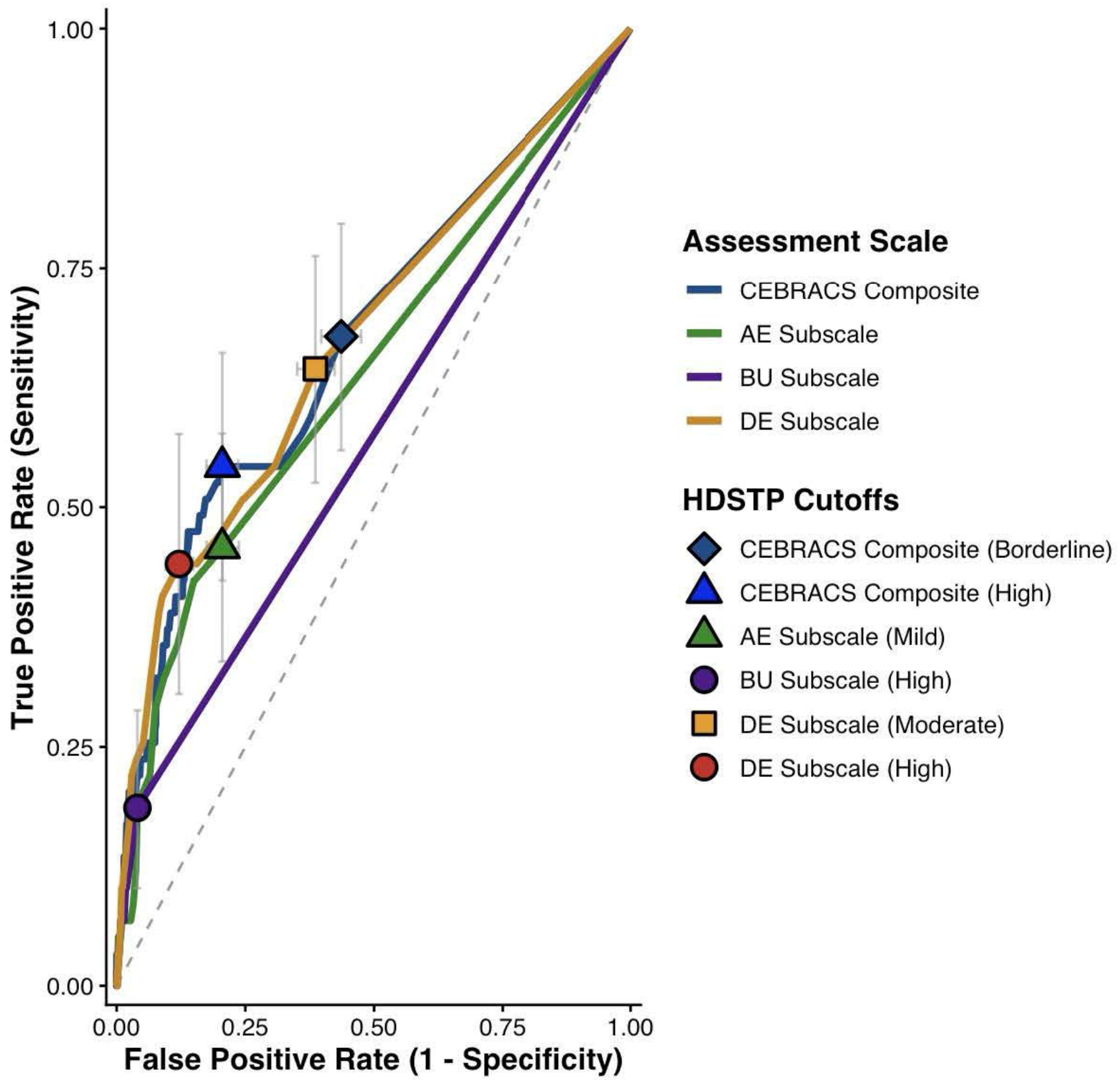
Classification performance of CEBRACS CFA-weighted RSM logit models and HDSTP cutoffs (n = 678) *Note.* Continuous colored lines display classification trajectories for the Compensatory Eating Behaviors in Response to Alcohol Consumption Scale (CEBRACS) composite and subscales, calibrated to account for the non-clinical floor effect. Models represent confirmatory factor analysis (CFA)-weighted rating scale model (RSM) logit analyses. Geometric markers designate the optimized Hierarchical Dual-Cutoff Screening-Triage Protocol (HDSTP) cutoffs. Error bars represent 95% confidence intervals for sensitivity (vertical) and 1 – specificity (horizontal) at each HDSTP cut-point. The diagonal dashed line indicates chance classification accuracy (AUC =.50).

Pairwise DeLong tests identified DE, here designated CEBRACS-8, as the sole candidate for short-form validation. Selection was guided by point-estimate optimization, as CEBRACS-8 achieved an identical match to the composite AUC and 95% CI (AUC =.68, 95% CI [.60,.75]), whereas AE exhibited lower discriminatory capacity (AUC =.64, 95% CI [.57,.71]). Despite identical global AUCs, threshold-specific point parameters of the composite and CEBRACS-8 frameworks diverge. The upper composite threshold yielded a lower LR^+^, specificity, and PPV (LR^+^ = 2.64; 54.24% sensitivity, 79.48% specificity, 20.12% PPV) than the upper CEBRACS-8 threshold, which trades sensitivity to optimize specificity, PPV, and discriminatory weight (LR^+^ = 3.64; 44.07% sensitivity, 87.88% specificity, 25.85% PPV). Consequently, while CEBRACS-8 preserves the composite’s global classification capacity, its elevated LR^+^ provides an optimized operational threshold that maximizes rule-in precision, serving as the empirical basis for a screening short form.

### HDSTP

ROC-validated thresholds were structured into the HDSTP (Supplementary Table S6) to mitigate floor effects and optimize screening triage. The HDSTP operationalizes global risk at Tier 1 via raw composite scores, back-transformed from weighted-logits. Low global risk is established at a score of 21 and the borderline interval applies a sensitivity-maximized threshold (≥ 22, sensitivity = 67.80%, LR^+^ = 1.55) mandating Tier 2 subscale profiling. High global risk utilizes a specificity-maximizing threshold (≥ 26, specificity = 79.48%, LR^+^ = 2.64) to prompt clinical referral. At Tier 2, pathways track diagnostic weights to identify domain-specific triage risk levels. Mild risk maps to AE (≥ 8, LR^+^ = 2.23), where flat parameter distributions reflect low-severity symptom clustering. Moderate risk falls within DE’s intermediate interval (9–13, sensitivity = 64.41%, LR^+^ = 1.67) to optimize early detection. High domain risk relies on specificity-maximizing thresholds, including DE (≥14, specificity = 87.88%, LR^+^ = 3.64) and BU (≥ 7, specificity = 95.96%, LR^+^ = 4.61) with both structurally validated by RSM parameters indicating high item difficulty. Given independent subscale LR^+^s fall below the 5.0 rule-in benchmark, they are compounded with the baseline borderline global risk profile via sequential multiplication, mathematically justifying clinical escalation.

Alternatively, the CEBRACS-8 matrix (Supplementary Table S7) bypasses composite calculation by using DE as a proxy for global screening. Within this framework, a score of 8 identifies low standalone risk, indicating a negative global screen. The intermediate score configuration (9–13) establishes moderate standalone risk (LR^+^ = 1.67), warranting short-interval monitoring and DE-specific psychoeducation, while crossing the upper-bound threshold (≥ 14) defines high standalone risk (LR^+^ = 3.64), confirming a positive global screen and mandating a clinical referral.

Conversion charts were developed to translate raw scores into weighted logits. For comprehensive multi-domain evaluation, raw total scores map directly onto WCD-severity metrics (Supplementary Table S8). To manage scores within the borderline global risk interval and contextualize global positive screen subscale intersections, the current study operationalized triage routing and actionable recommendations using a compounded LR^+^ benchmarking framework (Supplementary Tables S9 and S10). For expedited triage, raw CEBRACS-8 scores map onto DE-severity logits for global WCD tracking (Supplementary Table S11). All developed tables integrate ROC-derived cutoffs to serve as reference keys for electronic screening applications.

#### HDSTP distribution

The HDSTP two-tier screening framework partitioned the CCA sample into distinct risk strata based on ROC thresholds, routing participants through mutually exclusive global and subscale pathways (Supplementary Table S12). Observed DE distributions provide the empirical baseline for CEBRACS-8 thresholds. When parsing the composite borderline score band (*n* = 152) into mutually exclusive subscale profile intersections, respondent profiles were predominantly characterized by elevations restricted to a single subscale. The largest subgroup consisted of individuals with moderate DE scores (*n* = 108, 71.1%), followed by mild AE scores (*n* = 27, 17.8%). Dual subscale elevations were observed in a minority of cases, primarily driven by concurrent mild AE and moderate DE elevations (*n* = 16, 10.5%), alongside an isolated case of concurrent moderate DE and high BU (*n* = 1, 0.7%). No respondent profiles displayed any intersections involving high DE or triple-subscale cutoff elevations. After accounting for compounded subscale diagnostic weights exceeding the 5.0 benchmark, the dual subscale cutoff intersections (n = 17, 11.2%) observed within the composite borderline score band yielded an 11.2% positive screening rate, halving the initial 22.4% of respondents identified as borderline global screens at Tier 1.

Parsing the high composite cutoff group (*n* = 157) into mutually exclusive subscale profile intersections revealed dual subscale elevations in 51.0% of cases (*n* = 80). The most frequent combinations were concurrent mild AE with either high DE (*n* = 45, 28.7%) or moderate DE (*n* = 31, 19.7%), followed by the less frequent pairings of high BU with high DE (*n* = 3, 1.9%) or moderate DE (*n* = 1, 0.6%). Subscale cutoff intersections restricted to a single subscale driver were the next largest subgroup (*n* = 48, 30.6%), led by isolated presentations of high DE (*n* = 30, 19.1%), followed by moderate DE (*n* = 12, 7.6%) and mild AE (*n* = 6, 3.8%). The remaining respondents displayed triple-subscale elevations (*n* = 29, 18.5%), which consisted of mild AE and high BU paired with either high DE (*n* = 23, 14.6%) or moderate DE (*n* = 6, 3.8%). No respondents exhibited isolated high BU elevations or concurrent mild AE and high BU scores in the absence of DE cutoffs.

Pearson’s chi-square tests of independence revealed baseline gender differences in overall CRS prevalence (χ² [1] = 13.91, FDR-adjusted *p* <.01). The estimated CRS prevalence was significantly higher among females, as compared to male counterparts (Supplementary Table S12). In contrast, subsequent test positivity rates across all six CEBRACS cutoffs did not differ significantly by gender.

A follow-up logistic regression analysis (*n* = 678) evaluated whether the predictive utility of the screening thresholds was moderated by gender, using the CRS. The interaction terms were non-significant for both the borderline (*B* = 0.37, *p* =.78) and high global risk cutoffs (*B* =-0.50, *p* =.59), confirming that screening thresholds demonstrate invariant predictive utility across genders. Holding alternate variables constant, scoring in the high global risk tier and identifying as female elevated the odds of meeting the CRS by factors of 6.96 (*B* = 1.94, *p* =.02) and 4.62 (*B* = 1.53, *p* =.04), respectively.

#### Cross-validation

A 10-fold stratified cross-validation confirmed parameter stability and out-of-sample diagnostic utility for the classification matrix. The composite high-sensitivity threshold, which establishes the lower boundary for the intermediate triage score band, demonstrated stable performance across validation folds. This cutoff yielded a cross-validated mean out-of-sample sensitivity of 67.33% (*SD* = 14.21%) and a mean out-of-sample specificity of 56.55% (*SD* = 5.83%), closely approximating full-sample parameters. The higher fold-to-fold variance in sensitivity is mathematically expected given the non-clinical sample’s low prevalence rate (8.7%), which restricted at-risk cell size per validation fold. This effect is further illustrated at the stricter upper boundary, where the mean out-of-sample sensitivity dropped to 52.33% and variance increased sharply (*SD* = 22.34%, mean specificity = 79.63%, *SD* = 4.98%). Tier 2 subscale cutoffs displayed high resilience to sample-specific variance. Within DE, the lower boundary achieved a mean out-of-sample sensitivity of 64.00% (*SD* = 16.01%) and a mean specificity of 61.55% (*SD* = 5.50%). Conversely, the rule-in cutoff achieved a stable mean out-of-sample specificity of 87.87% (*SD* = 3.98%). Concurrently, the AE cutoff achieved a mean specificity of 79.49% (*SD* = 4.42%), and the BU threshold achieved a mean specificity of 96.29% (*SD* = 1.87%). This restricted variance window across all subscales supports the structural stability of the logit-weighted structure, demonstrating that the high-specificity rule-in boundaries maintain precise triage parameters across validation folds.

### CEBRACS-8 validation

Following ROC analyses indicating that DE exhibited an equivalent AUC to the composite scale, a series of post hoc analyses were conducted to evaluate CEBRACS-8’s screening utility. Given that this 8-item subset comprises the exact items from DE, its unidimensional construct representation and item-level equity are supported by the CFA and RSM analyses presented earlier, which demonstrated robust structural fit (Table 3), adequate item fit, and no significant gender-based DIF (Supplementary Table S1).

**Table 3.** Summary of Model Fit Indices for Confirmatory Factor Analyses (*N* = 750)

| **Model** | **χ<sup>2a</sup>** | ***df*** | **CFI** | **TLI** | **RMSEA** |
|---|---|---|---|---|---|
| SO-CFA Three-Factor CEBRACS<sup>b</sup> | 385.557*** | 186 | .99 | .99 | .04 |
| Alcohol Effects | 74.533*** | 14 | .99 | .99 | .08 |
| Bulimia | 17.113* | 9 | .99 | .99 | .04 |
| Dietary Restraint and Exercise | 112.074*** | 20 | .98 | .98 | .08 |

<sup>a</sup> χ<sup>2</sup>-value significance for the measurement models; <sup>b</sup>Second-order confirmatory factor analysis for the three-factor Compensatory Eating Behaviors in Response to Alcohol Consumption Scale (CEBRACS).
\*p<.05; \*\* p<.01; \*\*\*p<.001

**Table 4.** Three-Factor CEBRACS SO-CFA Factor Structure (*N* = 750)^a^.

| **Items** | **Factor 1** | **Factor 2** | **Factor 3** | **G<sup>b</sup>** |
|---|---|---|---|---|
| *Alcohol Effects* |  |  |  | .87 |
| Before — eating less during meal(s) to get drunker (item 1) | .89 |  |  |  |
| Before — eating less during meal(s) to feel AE faster (item 3) | .97 |  |  |  |
| Before — skipping meal(s) to feel AE faster (item 6) | .95 |  |  |  |
| During — eating less than usual to feel AE faster (item 7) | .96 |  |  |  |
| During — not eating at all to feel AE faster (item 9) | .91 |  |  |  |
| During — eating less than usual to get drunker (item 12) | .97 |  |  |  |
| During — not eating at all to get drunker (item 14) | .94 |  |  |  |
| *Bulimia* |  |  |  | .92 |
| Before — laxative use (item 5) |  | .95 |  |  |
| During — diuretic use (item 8) |  | .95 |  |  |
| During — laxative use (item 13) |  | .99 |  |  |
| After — diuretic use (item 15) |  | .92 |  |  |
| After — laxative use (item 17) |  | .97 |  |  |
| After — vomiting (item 19) |  | .88 |  |  |
| *Dietary Restraint and Exercise* |  |  |  | .90 |
| Before — exercising (item 2) |  |  | .81 |  |
| During — eating low-calorie foods (item 10) |  |  | .86 |  |
| During — drinking low-caloric alcoholic drinks (item 11) |  |  | .80 |  |
| After — eating low-calorie foods during meal(s) (item 16) |  |  | .87 |  |
| After — exercising (item 18) |  |  | .82 |  |
| After — eating less during meal(s) (item 20) |  |  | .92 |  |
| Before — skipped meal(s) (item 4) |  |  | .95 |  |
| After — skipped entire day or more of eating (item 21) |  |  | .92 |  |

<sup>a</sup> Compensatory Eating Behaviors in Response to Alcohol Consumption Scale (CEBRACS) second-order confirmatory factor analysis (SO-CFA) standardized factor loadings; <sup>b</sup>General factor.

A 10-fold stratified cross-validation was conducted to ensure CEBRACS-8’s parameter stability was not due to sample-specific variance. The threshold for the moderate standalone risk band replicated reliably across validation folds (mean sensitivity: 64.00%, *SD* = 16.01%; mean specificity: 61.55%, *SD* = 5.50%), a profile that closely converges with original-sample parameters. Furthermore, the upper cutoff yielded robust out-of-sample performance (mean sensitivity: 43.67%, *SD* = 24.74%; mean specificity: 87.87%, *SD* = 3.98%). The high out-of-sample specificity mean, and narrow *SD* demonstrate that classification boundaries remained stably aligned with the population distribution, offering empirical support for the structural integrity of the dual-cutoff framework in mitigating the non-clinical floor effect irrespective of sample variations.

After establishing the structural stability of CEBRACS-8, its internal consistency and classification concordance with the composite were evaluated using ordinal metrics. CEBRACS-8 exhibited excellent reliability (*ω*_t_ =.95; α =.95). A 3×3 concordance matrix was used to examine classification convergence across the multi-tier triage framework. To account for the floor effect and risk variations, ordinal tiers were matched between composite and CEBRACS-8 categories (low: 21 vs. 8; moderate: 22–25 vs. 9–13; and high: ≥ 26 vs. ≥ 14). To penalize larger classification distances across the ordinal framework, a weighted Cohen’s kappa was calculated, revealing high classification convergence across the multi-tier system (*κ_w_* =.835, 95% CI [.803,.867], *p* <.001). The concordance matrix demonstrated diagonal alignment, with no severe misclassifications reflected between the high- and low-risk tiers. These findings confirm that CEBRACS-8 preserves the tiered classification integrity of the composite administration.

Hierarchical logistic regression confirmed that CEBRACS-8 incrementally predicted CRS risk beyond variance accounted for by gender (Supplementary Table S13). Controlling for CEBRACS-8 total scores, gender was a robust predictor, with females exhibiting 4.14 times higher odds of being classified at-risk than males (OR = 4.14, 95% CI [1.86, 9.22], *p* <.001). Each one-unit increase in the CEBRACS-8 was associated with a 15.2% increase in the odds of at-risk classification (OR = 1.15, 95% CI [1.10, 1.21], *p* <.001). Model 2 significantly improved overall fit, increasing total variance explained to a Nagelkerke R² of .156 and capturing an additional 10.6% of unique variance (ΔR² =.106, Δχ² [1] = 33.53, *p* <.001). The findings confirm that CEBRACS-8 accounts for significant incremental variance in model fit and serves as a unique predictor of at-risk status beyond gender.

To optimize short-form administration, TPAS was utilized to establish the administrative ordering of CEBRACS-8 via a temporally stratified behavior-severity progression (Supplementary Table S14).

## Discussion

This investigation examined the hierarchical structural integrity and screening utility of the CEBRACS for identifying early-risk WCD within a non-clinical college sample. Given that standard analytical approaches fail to control for the pronounced floor effect observed in non-clinical cohorts, the existing literature has often mischaracterized the CEBRACS as lacking structural integrity (Choquette et al., 2020; Meinerding et al., 2024). To mitigate this artifact, our structural verification served as the foundational phase of a broader psychometric evaluation.

Extending on Enea et al. (2026)’s first-order, three-factor structure, SO-CFA results confirmed a robust hierarchical multidimensional framework, thereby justifying composite score utilization. The psychometric integrity of each subdomain was preserved by linearizing the distribution via independent subscale RSMs rather than a single pooled analysis. These independent calibrations permitted response category thresholds to align with the behavioral severity of each subdomain, preventing cross-domain parameter distortion and yielding unbiased item fit statistics. Item fit statistics, difficulty hierarchies, and reliability parameters operated as complementary facets within the independent subscales, reflecting the expected behavioral distribution of a non-clinical cohort. DE demonstrated optimal model-conforming fit, mapping a wide difficulty continuum. This structural alignment formed a stable item ladder capable of tracking risk progression with continuous reliability, as indicated by robust global item reliability and separation indices. Conversely, AE spanned an intermediate, stepped difficulty range, exhibiting mild response noise isolated to its highest-difficulty items, a pattern which remained within model-conforming bounds and was psychometrically expected due to the low density of severe behavior endorsement. Despite mild measurement noise, high item separation and reliability metrics confirmed AE’s item hierarchy stability.

In contrast, BU demonstrated a narrow difficulty range, severe floor compression, and high item response predictability. Rather than implying structural scale flaws, this compression reflects response homogeneity and uniform item rejection of high-severity bulimic behaviors within the non-clinical sample, as documented in WCD literature (Rahal et al., 2012). While BU’s item separation of zero precludes a progression of risk, its narrow logit span acts as a uniform threshold, yielding pronounced response predictability that optimizes high-specificity classification. Notably, after composite metric alignment, Item 15 (reactive diuretic use) emerged as the zero-logit reference point for the composite, functioning as a baseline that separates advanced risk indicators from frequently endorsed compensatory behaviors. This structural alignment supports the composite’s utility as a screening tool capable of tracking progressive WCD severity across non-clinical cohorts.

From a screening perspective, these structural correspondences yield distinct advantages. DE’s continuous difficulty hierarchy progression captures granular risk variations, whereas AE’s mild noise enhances sensitivity for early-risk transitioning, and BU’s narrow logit span serves as a high-specificity binary classifier optimized for ruling out low-risk individuals. This collective screening focus is further supported by the modest person reliability and person separation coefficients across subscales, which prioritizes the reliable identification of broad risk strata over the precise ranking of individuals across non-clinical samples.

To confirm screening equity, gender-based DIF was evaluated within each independent subscale as a deliberate strategy to mitigate the non-clinical floor effect. Given that scale-level invariance can inadvertently obscure localized item distortions through cancellation effects, and previous validation established CEBRACS gender invariance restricted to a first-order, scale-level examination (Enea et al., 2026), gender-based DIF was examined as a prerequisite to screening classification. Unadjusted analyses detected non-uniform DIF for Items 8 and 19, though neither remained statistically significant following multiple-comparison corrections. Methodologically, severe floor effects truncated cell sizes across gender-by-severity strata, rendering the DIF analysis underpowered to retain significance following family-wise error adjustments. However, the opposing directional effect sizes found among low-severity respondents reveal a potential aggregate-level DIF cancellation effect, providing an empirical explanation for the scale-level invariance reported by Enea et al. (2026).

Specifically, within low-severity strata, females demonstrated a greater likelihood of endorsing self-induced vomiting following a drinking episode, whereas males demonstrated a greater likelihood of endorsing diuretic use during a drinking episode. While female endorsement of self-induced vomiting to offset alcohol-related calories is documented among non-clinical college females (Knight et al., 2017), the corresponding pattern of males engaging in diuretic use for the same purpose emerged as a novel observation in the present sample. These divergent directional tendencies underscore that bulimic compensatory behaviors are not exclusive to females, highlighting the value of gender-informed campus prevention frameworks.

Given these gender-specific endorsement behaviors stem from meaningful underlying effect sizes, a potential for localized item variance remains despite the lack of post-correction statistical significance. Consequently, these two indicators should not be utilized as standalone markers for cross-gender comparisons. Nonetheless, their retention does not compromise composite screening utility due to mathematical cancellation of the opposing biases at the aggregate level. This gender invariance extends across remaining AE and DE items, which demonstrated negligible DIF effect sizes.

Building upon this verified item-level stability, ROC analyses and DeLong tests confirmed statistically equivalent classification accuracy when comparing raw sum scores against CFA-weighted RSM logits across all domains. This overarching statistical congruence demonstrated that the underlying ordinal classification hierarchy remains stable despite severe floor-compression. Within this framework, the logit model provided marginal optimization of the composite sensitivity threshold; nevertheless, it retains distinct screening utility by converting the floor-inflated score distribution into a continuous probability gradient, thereby facilitating more granular risk thresholding than the compressed raw sum score model permits.

Consequently, subsequent internal AUC model comparisons were restricted to the logit framework, revealing that the composite AUC exhibited no statistical difference when compared against the AE or DE AUCs. This statistical equivalence indicated that within a non-clinical college cohort, the composite’s overall classification capacity is saturated by the variance and baseline behaviors captured by AE and DE.

However, while DE’s AUC was mathematically identical to the classification accuracy of the composite, AE exhibited lower discriminatory capacity. Within the non-clinical college sample, DE operated as the primary high-variance driver of classification performance across the entire instrument. Thus, despite a deliberate narrowing of construct breadth by omitting AE and BU behaviors, prioritizing this subdomain for short-form development was statistically justified. This selection was confirmed by threshold classification metrics, which supported the short form’s selection given its upper threshold optimized specificity, PPV, and discriminatory weight beyond the composite’s original baseline performance, while preserving comparable lower-bound sensitivity to that of the composite. Post hoc analyses further corroborated CEBRACS-8’s psychometric viability via robust internal consistency, classification concordance, predictive validity and internal cross-validation metrics.

These findings yield practical implications for the short-form’s screening utility. CEBRACS-8’s preservation of baseline sensitivity offers an efficient screening alternative that minimizes false negatives while reducing respondent burden. Concurrently, the short-form’s upper threshold optimizes rule-in precision beyond the composite’s original parameters, establishing a reliable boundary for a composite-positive screen. Furthermore, the structural resilience of CEBRACS-8’s classification boundaries are supported by the latent variable framework. Given the underlying classification hierarchy remains stable despite severe floor compression, the short-form remains a theoretically grounded and psychometrically valid tool for rapid campus screening triage.

Achieving this validity, however, required departing from standard conventions, as a single-cutoff approach poses inherent limitations in screening utility by forcing an impractical choice between generating a large volume of false positives or failing to detect emerging WCD risk (Trevethan, 2017). To address these limitations, the HDSTP was developed as an operational protocol within the present study. Extending the structural utility of sequential assessment logic (Cronbach & Glaser, 1965), this study’s proposed framework configures a single-instrument into a two-tier sequential gating structure that employs a double-threshold design (Kraemer, 1992) to address floor compression and balance baseline screening sensitivity with specificity. In this protocol, a lower cutoff is required as a safety net to optimize sensitivity, while a higher cutoff ensures clinical resources are not overwhelmed by false positives, thereby maximizing specificity. Within the HDSTP framework, a gray zone approach (Coste & Pouchot, 2003) is operationalized via the designation of an intermediate global risk zone to isolate sub-threshold high-risk composite scores without altering the underlying scoring model. Rather than forcing a premature binary classification on these individuals, this middle band prompts Tier 2 sequential triage routing. This secondary tier allows high-specificity subscale drivers, such as BU, to function as conditional tie-breakers, leveraging compounded diagnostic weighting to resolve the intermediate Tier 1 screen. HDSTP’s dual-cutoff tiered protocol preserves the high specificity required to protect university healthcare resources from false positives while maintaining a sensitive safety net for emerging WCD risk. Of note, the same dual-cutoff screening-triage protocol (DSTP) is also applied to the newly validated CEBRACS-8; however, rather than executing sequentially through a hierarchical structure, the short-form utilizes these dual thresholds within a direct, non-hierarchical routing matrix that operates based on distinct triage risk categories derived from diagnostic weights.

While both the HDSTP and DSTP frameworks are optimized for college screening, their relative utility is dictated by specific operational constraints, resource availability, and the baseline WCD prevalence of the target student cohort. The HDSTP is best suited for integrated, high-resource university settings capable of accommodating broad screening sensitivity, as well as for targeted, high-prevalence student cohorts, whereas the DSTP is optimized for high-volume, low-resource college environments.

Given WCD operates at the intersection of disordered eating behaviors and alcohol misuse, HDSTP is optimal within integrated campus wellness networks using centralized electronic student health records. HDSTP’s two-tier framework yields a granular subscale profile that allows multidisciplinary campus teams to formulate domain-specific tailored support strategies rather than relying on a binary threshold. Specifically, the HDSTP is preferred within high-resource, low-volume settings due to their infrastructure capacity to manage the operational demands of a sensitivity-maximized Tier 1 threshold and the resulting elevated rate of global positive screens. However, a low-volume institutional population ensures the number of Tier 2 positive screens remains operationally feasible, ruling in only high-risk individuals while preserving clinical referral resources.

The hierarchical protocol is also psychometrically superior when screening targeted, high-prevalence student cohorts, such as athletic programs or Greek-life organizations, where the baseline rate of WCD is elevated (Ward et al., 2015). The HDSTP utilizes its conditional subscale framework to filter this elevated positive screen volume, enhancing screening precision to isolate high-risk individuals and conserve downstream clinical resources. Conversely, the single-stage CEBRACS-8 protocol is optimized for high-volume, low-resource campus screening prioritizing operational efficiency and minimized respondent burden. It is particularly suited for large-scale public health screenings, understaffed university wellness settings requiring strict rule-in thresholds, and primary prevention initiatives targeting general undergraduate populations. Consequently, the empirical validation of the CEBRACS-8 and the accompanying dual-cutoff protocols provide operationally efficient alternatives that minimize participant response burden and testing fatigue during large-scale campus screenings by compressing test length and routing workflows without compromising classification accuracy.

### Strengths

A primary methodological strength of this investigation is the sequential alignment of the instrument’s structural verification and its screening utility. Confirming the hierarchical factor structure of the CEBRACS provided the necessary framework for evaluating its accuracy in identifying early-risk individuals. Furthermore, the use of Rasch TSE established a sample-invariant foundation for the instrument’s composite scoring, rendering the raw-to-logit score conversion charts developed in this study a stable mathematical baseline for future benchmarking within clinical populations without requiring sample-dependent scale recalibration. Specifically, this metric invariance provided a uniform baseline in the present study for implementing classification thresholds tailored to a non-clinical student population distribution. Operationally, these charts optimize campus screening workflows by condensing complex conditional logic into intuitive reference guides formatted with action-oriented headers, minimizing human calculation error and facilitating integration into digital screening protocols that offer compatibility with campus data systems and integrated student health records.

Beyond enhanced screening efficiency, the benefits of the RSM linearization performed in this study extend to the demonstration of transformation invariance through the comparative ROC framework and the optimization of downstream parametric statistical modeling. Proactively demonstrating that the raw-to-logit scaling yields equivalent classification metrics and cutoffs serves a vital dual purpose. For campus practitioners, it confirms that the scaling process does not compromise the field utility of the screening thresholds. Simultaneously, for quantitative researchers, it validates the structural integrity of a linearized logit metric that is mathematically optimized for future parametric modeling. Under the severe floor effect evidenced within non-clinical college samples, raw sum scores violate assumptions of normality and uniform variance, introducing systematic bias into predictive modeling. By non-linearly expanding the compressed ends of the distribution, the CFA-RSM framework transformed the skewed ordinal data into an interval-scale metric. This linearization is critical for ensuring the accurate estimation of WCD structural invariance, item-difficulty trajectories, and incremental change over time in future research, where raw score shifts at the floor do not equate to identical shifts at the severe end of the WCD continuum. Given that the CFA-RSM framework establishes a direct, one-to-one mathematical correspondence between a respondent’s total sum score and their estimated latent WCD level, subsequent investigators can bypass latent variable estimation software. For academic investigations involving parametric modeling, researchers can utilize the conversion charts provided herein (Supplementary Tables S8 and S11) to translate raw composite and subscale scores directly into their respective latent logit metrics via basic lookup commands in standard statistical packages. This conversion workflow mitigates the severe floor-induced heteroscedasticity inherent to raw data, maximizing the scale’s utility for advanced statistical research.

Complementing this interval-scale metric transformation, the development of the TPAS framework within this study stands as a methodological strength, introducing a structurally optimized approach to CEBRACS administration via a temporally stratified, behavior-severity progression. This design leverages the original scale’s temporal wording to minimize retrospective recall bias, while systematically escalating item difficulty to increase screening accuracy and mitigate defensive underreporting. Organizing both the composite and CEBRACS-8 through this hybrid approach fosters greater respondent transparency by introducing normative baseline behaviors at the onset of each drinking phase, serving as a psychological buffer that builds rapport and stabilizes response patterns before items of higher behavioral severity are encountered. This structural ordering aligns the scale’s peak measurement precision with the high density of low-risk individuals in the non-clinical population, thereby optimizing the instrument’s capacity to differentiate between low- and early-risk students.

Another empirical strength of this investigation lies in the optimization of its classification accuracy through the implementation of college-student-validated AUDIT-C thresholds (DeMartini & Carey, 2012), rather than general adult benchmarks that can artificially inflate risk classification for normative campus drinking behaviors. Although the gender-tailored criteria resulted in a higher baseline prevalence among female participants, this approach maximized measurement fidelity for the dual-risk criterion.

The methodological rigor of the optimized classification model was further reinforced by the use of a 10-fold stratified cross-validation protocol. Given the susceptibility to classification model overfitting in floor-affected datasets (Kuhn & Johnson, 2013), this protocol subjected the triage thresholds to out-of-sample validation, where consistent replication of the classification metrics across independent iterations confirmed that the model was robust against capitalization on chance, providing the empirical justification required for subsequent external campus-testing.

A cornerstone translational strength of this study is the formulation of the HDSTP, a two-tier screening-triage protocol that unifies these cross-validated classification metrics with the underlying latent calibrations for campus screening implementation. Developed in the present investigation to explicitly capture subclinical classification thresholds within a floor effect, the HDSTP leverages a dual-cutoff strategy that isolates intermediate composite scores into a designated borderline band to preserve screening sensitivity while mitigating the inflation of false-negative rates caused by floor compression. The operational execution of this protocol is driven by a sequential gating mechanism that converts complex latent variable transformations into a single, hierarchical workflow, translating advanced psychometric modeling into an actionable and accessible campus screening framework.

### Limitations and future directions

A primary limitation of this study is the pronounced floor effect on the composite scale within the non-clinical sample, which restricted score variance and compromised the utility of a single-threshold binary classification system. In response to this structural constraint, the present investigation developed the HDSTP two-tier triage protocol, implementing a dual-cutoff strategy to isolate intermediate scores into a designated borderline global risk category, thereby mitigating the impact of raw floor compression on overall classification accuracy.

Furthermore, this floor-truncated variance introduced statistical underpowering at the subgroup level. Subsequent stratification by gender and risk severity yielded insufficient cell sizes to definitively evaluate item-level gender differences; thus, the observed absence of gender-based DIF must be interpreted with caution. Considerably larger sample sizes are required to detect polytomous non-uniform DIF when extreme floor effects or multiple-comparison adjustments are present (Scott et al., 2009). Consequently, descriptive logit contrasts for BU were likely obscured by a power deficit rather than a genuine absence of underlying group variance.

Another limitation concerns the reliance on observed raw scores across the study’s gender-baseline, composite threshold, and short-form incremental predictive analyses. While interval-scale RSM logits provide superior precision and mitigate floor compression, raw scores were maintained to ensure the findings remain actionable across diverse campus screening environments, regardless of whether intake protocols utilize digital or manual summation. Since the initial calibration confirmed that the logit conversion stabilizes metric sensitivity rather than altering the direction or significance of predictions, these models offer a practical yet conservative estimate of screening utility.

Several avenues for future research are warranted to maximize the utility and generalizability of the developed campus screening frameworks. First, independent replication studies should implement the established fixed classification thresholds a priori across diverse non-clinical college samples to evaluate demographic generalizability and ensure cross-sample stability. Second, prospective longitudinal designs should track student cohorts over time to determine if the continuous subclinical variance captured by CEBRACS-8 serves as a reliable predictor of risk progression. Third, future campus validation studies should administer the short-form as an independent instrument to confirm that its psychometric integrity replicates outside the context of the composite, thereby accounting for potential item-context and priming effects. Finally, evaluating the instrument within a clinical cohort, where upper-threshold response categories would be actively endorsed, is a critical avenue for future research to determine if expanded item variance would uncover a graded risk hierarchy capable of diagnostic tracking. Testing the tool in an environment with higher symptom endorsement rates will increase item variance, reveal potential gender-based DIF, and clarify how these established non-clinical thresholds translate into formal diagnostic boundaries. This line of inquiry will confirm whether scale adaptations are required to ensure long-term construct fairness and measurement invariance across diverse clinical and non-clinical populations.

## Conclusion

This study demonstrates that the low-variance constraints and pronounced floor effect evidenced by the CEBRACS in non-clinical college samples are not inherent instrument flaws, as the scale exhibits psychometric robustness when evaluated under a CFA-weighted RSM framework. By replacing traditional unweighted sum-score methods with an item response theory framework calibrated via a JMLE algorithm, these findings indicate that prior structural criticisms were artifacts of classical psychometric modeling rather than absolute limitations of the instrument. At the item level, although no individual items demonstrated definitive gender-based DIF following multiple-testing corrections, unadjusted trends suggest a potential measurement bias for two BU items; therefore, while the aggregate subscale remains psychometrically sound for cross-gender comparisons, findings caution against utilizing flagged items for item-level benchmarking.

The present investigation establishes the screening utility and psychometric rigor of the HDSTP, a two-tier screening-triage protocol developed within this study that operationalizes this calibrated baseline through an integrated, factor-weighted logit model. By directly addressing the structural challenges and statistical instability of a floor effect within the non-clinical college population, this optimized HDSTP matrix replaces unweighted, binary screening boundaries with a tiered risk-stratification protocol. This systematic framework achieves a structured operational cascade, evaluating the sample via broad composite screening with dual high-sensitivity and high-specificity thresholds to isolate an intermediate risk band at Tier 1, before routing at-risk individuals into targeted Tier 2 subscale profiling to filter clinical referrals. By isolating the intermediate risk band and applying conditional subscale logic, this screening framework maximizes classification accuracy and screening efficiency while minimizing unnecessary assessment burden on low-risk respondents. Accompanied by the raw score-to-logit conversion charts developed herein, these campus screening protocols account for fluctuating subclinical WCD behaviors while routinely delineating subclinical risk profiles within moderate-risk subsamples. This approach translates advanced statistical scoring into practical screening utility, establishing a scalable framework for automated triage optimized to detect early WCD risk within the non-clinical college population to direct targeted interventions.

## Data Availability

The data that support the findings of this study are available from the corresponding author upon reasonable request.

## Notes

### Competing Interest Statement

The authors have declared no competing interest.

### Clinical Trial

NCT02941497

### Clinical Protocols

https://clinicaltrials.gov/study/NCT02941497

### Author Declarations

Institutional Review Board at the University of Tennessee gave ethical approval for this work (UTK IRB-14-09366 B-XP).

### Funding

- USDA National Institute of Food and Agriculture: 2014-67001-21851

