## Supplementary Table for "Screening Utility and Short-Form Validation of the CEBRACS among Non-Clinical College Students: An Integrated CFA, Rasch, and ROC Analysis"

**Electronic Supplementary Material**

*Current Psychology*

Gail Castañeda, PhD ^1^, Mi Jung Lee, PhD^2^, Jaewon Kang, PhD^3*^, Sarah Colby, PhD^4^, Melissa Olfert, DrPH^5^, Tracey E. Barnett, PhD^6^, Anne E. Mathews, PhD^7^

**Affiliations:**

^1^Department of Occupational Therapy, College of Public Health and Health Professions, University of Florida

^2^Department of Health Outcomes & Biomedical Informatics, College of Medicine, University of Florida

^3^Department of Occupational Therapy, College of Health and Human Sciences, Colorado State University

^4^Department of Nutrition and Public Health Sciences, University of Tennessee

^5^Department of Human Nutrition and Foods, Davis College of Agriculture, Natural Resources and Design, West Virginia University

^6^Department of Quantitative and Qualitative Health Sciences, Kate Marmion School of Public Health, University of Texas at San Antonio

^7^Food Science and Human Nutrition Department, College of Agricultural and Life Sciences, University of Florida

*Jaewon Kang, PhD^3^, ^3^Department of Occupational Therapy, College of Health and Human Sciences, Colorado State University, USA. E-mail: jaewon.kang@colostate.edu

### **Table S1** *Three-Factor CEBRACS Item Measure, Standard Error, Infit/Outfit, and DIF Statistics*

| **Items** | **Measure (*δ*)** | **SE** | **Infit/**  **Outfit** | **U DIF^c^** | **Adj. U DIF^e^** | **U DIF FDR q-value** | **NU DIF^d^** | **Adj. NU DIF^e^** | **NU DIF FDR q-value** |
| --- | --- | --- | --- | --- | --- | --- | --- | --- | --- |
| *Alcohol Effects* |  |  |  |  |  |  |  |  |  |
| Item 14: During — not eating at all to get drunker | .79 | .15 | 1.16/.95 | .59 | — | — | .39^a^, .74^b^ | — | — |
| Item 6: Before — skipping meal(s) to feel AE faster | .76 | .15 | 1.35/.92 | .31 | — | — | .21^a^, .61^b^ | — | — |
| Item 9: During — not eating at all to feel AE faster | .27 | .13 | 1.48/1.37 | -.12 | — | — | -.07^a^,  -1.94^b^ | — | — |
| Item 12: During — eating less than usual to get drunker | .03 | .13 | .77/.77 | .16 | — | — | .24^a^,  -1.75^b^ | — | — |
| Item 7: During — eating less than usual to feel AE faster | -.24 | .12 | .73/.80 | .00 | — | — | -.05^a^, 1.37^b^ | — | — |
| Item 3: Before — eating less during meal(s) to feel AE faster | -.67 | .12 | .63/.65 | .03 | — | — | -.02^a^, 1.86^b^ | — | — |
| Item 1: Before — eating less during meal(s) to get drunker | -.96 | .11 | 1.31/1.37 | -.44 | — | — | -.25^a^,  -.10^b^ | — | — |
| *Bulimia* |  |  |  |  |  |  |  |  |  |
| Item 15: After — diuretic use | .32 | .29 | 1.34/1.07 | .73 | — | — | -.24^a^, 1.41^b^ | — | — |
| Item 13: During — laxative use | .20 | .27 | .95/.51 | -.33 | — | — | -.63^a^,  -.56^b^ | — | — |
| Item 17: After — laxative use | .20 | .27 | .58/.70 | .06 | — | — | .04^a^, .02^b^ | — | — |
| Item 8: During — diuretic use | -.12 | .26 | 1.28/1.45 | -1.11* | .19* | .08 | -2.77*^a^, .58^b^ | .46*^a^ | .21^a^ |
| Item 5: Before — laxative use | -.21 | .25 | .90/.92 | -.04 | — | — | .52^a^,  -.43^b^ | — | — |
| Item 19: After — vomiting | -.39 | .24 | 1.16/1.39 | .73* | .12* | .08 | 2.66*^a^,  -.79^b^ | .44*^a^ | .18^a^ |
| *Dietary Restraint and Exercise* |  |  |  |  |  |  |  |  |  |
| Item 21: After — skipped entire day or more of eating | 1.80 | .18 | 1.07/1.00 | -2.06* | .26* | .07 | -2.06*^a^, .00^b^ | .26*^a^ | .07^a^ |
| Item 4: Before — skipped meal(s) | .51 | .10 | 1.06/.86 | 2.06* | .26* | .07 | 2.06*^a^, .00^b^ | .26*^a^ | .07^a^ |
| Item 20: After — eating less during meal(s) | .39 | .10 | .90/.81 | .73*** | .09*** | .01 | .70*^a^, .85*^b^ | .09*^a^, .11*^b^ | .07^a^**,**  .10^b^ |
| Item 10: During — eating low-calorie foods | .19 | .09 | 1.10/.83 | -.13 | — | — | -.16^a^,  -.06^b^ | — | — |
| Item 16: After — eating low-calorie foods during meal(s) | -.14 | .08 | .82/.70 | .35 | — | — | .25^a^, .67^b^ | — | — |
| Item 11: During — drinking low-caloric alcoholic drinks | -.45 | .08 | 1.34/1.36 | -.20 | — | — | -.11^a^,  -.77^b^ | — | — |
| Item 2: Before — exercising | -1.03 | .07 | .99/1.03 | -.40** | .05** | .01 | -.36**^a^,  -.48^b^ | .05**^a^ | .05^a^ |
| Item 18: After — exercising | -1.27 | .06 | 1.02/.97 | .09 | — | — | .17^a^,  -.52^b^ | — | — |

*Note.* *N* = 750. CEBRACS = Compensatory Eating Behaviors in Response to Alcohol Consumption Scale; *δ* = RSM item difficulty parameter expressed in logits; DIF = differential item functioning; FDR = Benjamini-Hochberg false discovery rate. DIF contrast impact magnitudes are presented alongside unadjusted Mantel-Haenszel statistical significance. DIF contrasts are expressed in logits (male difficulty minus female difficulty); positive values indicate a female endorsement advantage, while negative values favor males. Following Benjamini-Hochberg FDR family-wise error adjustment, no uniform or non-uniform DIF maintained statistical significance below the nominal threshold (pFDR > .05). Em-dashes indicate that multiple-comparison adjusted p-values and test-length adjusted DIF contrast magnitudes were not required due to non-significant RSM-adjusted Mantel-Haenszel test values.

^a^Low-severity males versus low-severity females. ^b^High-severity males versus high-severity females.

ᶜUniform DIF. ᵈNon-uniform DIF values represent stratified logit contrast estimates for low- and high-severity strata, respectively. ᵉDIF contrast impact magnitude adjusted by test length. Adjusted DIF magnitudes < 0.43 logits indicate negligible practical impact.

* *p* ≤ .05. ** *p* ≤ .01. *** *p* ≤ .001 (all values unadjusted).

### **Table S2** *Three-Factor CEBRACS Item Parameter Estimates and Temporal-Progressive Administrative Sequencing (TPAS)*

| **Temporal Phase** | **Administrative Item Sequence** | **Subscale** | **Item Identifier and WCD Behavior Description** | **Equated Measure (δ)** | **Standard Error (*SE*)** |
| --- | --- | --- | --- | --- | --- |
| Pre-drinking | 1 | AE | Item 1: Eating less during meal(s) to get drunker | -1.18 | 0.11 |
|  | 2 | DE | Item 2: Exercising | -1.03 | 0.07 |
|  | 3 | AE | Item 3: Eating less during meal(s) to feel AE faster | -0.89 | 0.12 |
|  | 4 | BU | Item 5: Laxative use | -0.53 | 0.25 |
|  | 5 | DE | Item 4: Skipped meal(s) | 0.51 | 0.10 |
|  | 6 | AE | Item 6: Skipping meal(s) to feel AE faster | 0.54 | 0.15 |
| Intra-drinking | 7 | AE | Item 7: Eating less than usual to feel AE faster | -0.46 | 0.12 |
|  | 8 | DE | Item 11: Drinking low-caloric alcoholic drinks | -0.45 | 0.08 |
|  | 9 | BU | Item 8: Diuretic use | -0.44 | 0.26 |
|  | 10 | AE | Item 12: Eating less than usual to get drunker | -0.19 | 0.13 |
|  | 11 | BU | Item 13: Laxative use | -0.12 | 0.27 |
|  | 12 | AE | Item 9: Not eating at all to feel AE faster | 0.05 | 0.13 |
|  | 13 | DE | Item 10: Eating low-calorie foods | 0.19 | 0.09 |
|  | 14 | AE | Item 14: Not eating at all to get drunker | 0.57 | 0.15 |
| Post-drinking | 15 | DE | Item 18: Exercising | -1.27 | 0.06 |
|  | 16 | BU | Item 19: Vomiting | -0.71 | 0.24 |
|  | 17 | DE | Item 16: Eating low-calorie foods during meal(s) | -0.14 | 0.08 |
|  | 18 | BU | Item 17: Laxative use | -0.12 | 0.27 |
|  | 19 | BU | Item 15: Diuretic use | 0 | 0.29 |
|  | 20 | DE | Item 20: Eating less during meal(s) | 0.39 | 0.10 |
|  | 21 | DE | Item 21: Skipped entire day or more of eating | 1.8 | 0.18 |

*Note.* *N* = 750. δ = RSM item difficulty parameter expressed in logits; *SE* = standard error of the item difficulty estimate; AE = Alcohol Effects, BU = Bulimia, and DE = Dietary Restraint and Exercise. CEBRACS = Compensatory Eating Behaviors in Response to Alcohol Consumption Scale; WCD = weight-conscious drinking. Empty cells in the temporal phase column indicate continuation of the phase specified at the top of the block. The administrative order optimizes the scale’s structure by nesting items within their temporal drinking phases and sorting them progressively by behavioral severity. Because raw Rasch Rating Scale Model (RSM) item difficulties and standard errors (*SE*) are anchored to independent subscale metrics, Rasch true score equating (TSE) was applied via fixed-parameter location shifts anchored directly to the DE item-mean baseline. Items are ordered within each temporal block from easiest to hardest equated logit difficulty. Where localized metric ties occur across subscales, the item with the lower standard error is prioritized for maximum measurement precision.

### **Table S3** *Sensitivity Analysis Comparing Complete-Case and Pooled Pattern-Mixture Imputed ROC Curves Across Three-Factor CEBRACS Composite and Subscales*

| **Scale** | **CCA AUC**  **[95% CI]**  **(*n*= 678)** | **Pooled Imputed AUC**  **[95% CI]^a^**  **(*N* =750)** | **Methodological Conclusion^b^** |
| --- | --- | --- | --- |
| CEBRACS Composite | .68 [.60, .76] | .66 [.59, .73] | Stable / High Overlap |
| Alcohol Effects | .64 [.57, .71] | .62 [.56, .69] | Stable / High Overlap |
| Bulimia | .58 [.53, .63] | .57 [.52, .62] | Stable / High Overlap |
| Dietary Restraint and Exercise | .68 [.60, .75] | .68 [.61, .75] | Stable / High Overlap |

*Note.* CEBRACS = Compensatory Eating Behaviors in Response to Alcohol Consumption Scale; AUC = area under the receiver operating characteristic curve; CI = confidence interval; CCA = complete-case analysis. Missingness on the composite reference standard (8.93%, *n* = 67) resulted from missing items on the EAT-26, AUDIT-C or missing gender data required for gender-specific cutoffs. ^a^Imputed estimates and 95% confidence intervals were pooled using Rubin’s rules across five models (*m* = 5) using predictive mean matching (PMM). ^b^Parameter stability is demonstrated by the overlap of the 95% CIs and close alignment of the AUC point estimates between the CCA and delta-shifted imputed models.

### **Table S4** *Three-Factor CEBRACS Classification Performance with Raw Dual-Cutoff Scores (n = 678)*

| **Scale** | **Cutoff Score** | **Sensitivity (%) [95% CI]** | **Specificity (%) [95% CI]** | **PPV (%)**  **[95% CI]^a^** | **NPV (%)**  **[95% CI]^a^** | **AUC**  **[95% CI]** |
| --- | --- | --- | --- | --- | --- | --- |
| *AE* | ≥ 8^†^ | 45.76  [33.90 – 59.32] | 79.17  [75.80 – 82.37] | 17.31  [15.49 – 18.94] | 93.87  [92.90 – 95.13] | .64  [.57 – .71] |
|  | ≥ 9^‡^ | 42.37  [30.51 – 55.93] | 84.46  [81.73 – 87.34] | 20.62  [18.68 – 22.59] | 93.89  [92.95 – 95.11] | .64  [.57 – .71] |
| *BU* | ≥ 7* | 18.64  [10.17 – 28.81] | 96.15  [94.55 – 97.60] | 31.60  [28.73 – 33.51] | 92.54  [91.94 – 93.30] | .58  [.53 – .63] |
| *DE* | ≥ 9^†^ | 64.41  [52.50 – 76.27] | 61.38  [57.69 – 65.22] | 13.72  [12.58 – 14.66] | 94.76  [93.51 – 96.23] | .68  [.60 – .75] |
|  | ≥ 14^‡^ | 44.07  [32.16 – 55.93] | 87.82  [85.26 – 90.39] | 25.64  [24.17 – 26.56] | 94.28  [93.32 – 95.31] | .68  [.60 – .75] |
| *Composite* | ≥ 22^†^ | 67.80  [55.93 – 79.66] | 56.41  [52.72 – 60.42] | 12.91  [11.87 – 13.84] | 94.84  [93.50 – 96.45] | .68  [.60 – .76] |
|  | ≥ 26^‡^ | 52.54  [40.68 – 64.41] | 79.65  [76.28 – 82.69] | 19.75  [18.30 – 20.56] | 94.63  [93.60 – 95.74] | .68  [.60 – .76] |

*Note*. CEBRACS = Compensatory Eating Behaviors in Response to Alcohol Consumption Scale; AUC = area under the receiver operating characteristic curve; CI = confidence interval; PPV = positive predictive value; NPV = negative predictive value; AE = Alcohol Effects subscale; BU = Bulimia subscale; DE = Dietary Restraint & Exercise subscale. Confidence intervals for sensitivity and specificity were derived using 2,000 stratified bootstrap replicates. ᵃPPV and NPV are adjusted to reflect the non-clinical college population CRS prevalence of 8.70%.

^†^Tier 1 cutoffs utilize a sensitivity-weighted Youden index to optimize case-capture across the non-clinical college sample.

^‡^Tier 2 cutoffs utilize a standard Youden index, optimizing specificity due to the non-clinical college sample floor effect.

*Sensitivity-weighted Youden index collapsed onto the same mathematical cutoff as the standard Youden index.

### **Table S5** *Three-Factor CEBRACS Classification Performance with CFA-Weighted RSM Logit Dual-Cutoff Scores (n = 678)*

| **Scale** | **Logit Cutoff^a^ (Raw Score^b^)** | **Sensitivity (%) [95% CI]** | **Specificity (%) [95% CI]** | | **PPV (%) [95% CI] ^c^** | **NPV (%) [95% CI]^c^** | **AUC**  **[95% CI]** |
| --- | --- | --- | --- | --- | --- | --- | --- |
| *AE* | -4.61 (≥ 8) ^†^ | 45.76  [33.90, 57.67] | | 79.48  [76.41, 82.56] | 17.53  [15.63, 18.89] | 93.89  [92.91, 94.98] | .64  [.57, .71] |
|  | -3.73 (≥ 9) ^‡^ | 42.37  [30.51, 55.93] | | 84.98  [82.23, 87.72] | 21.05  [15.39, 27.42] | 93.91  [92.72, 95.25] | .64  [.57, .71] |
| *BU* | -3.98 (≥ 7) * | 18.64  [10.17, 28.81] | | 95.96  [94.35, 97.42] | 30.55  [27.27, 32.69] | 92.52  [91.92, 93.29] | .57  [.52, .62] |
| *DE* | -3.67 (≥ 9) ^†^ | 64.41  [52.54, 76.27] | | 61.39  [57.67, 65.11] | 13.72  [12.55, 14.66] | 94.76  [93.50, 96.23] | .68  [.60, .75] |
|  | -1.50 (≥ 14) ^‡^ | 44.07  [32.20, 57.63] | | 87.88  [85.14, 90.15] | 25.85  [19.15, 32.67] | 94.31  [93.12, 95.53] | .68  [.60, .75] |
| *Composite* | -4.37 (≥ 22) ^†^ | 67.80  [55.93, 79.66] | | 56.38  [52.67, 59.94] | 12.90  [11.74, 13.82] | 94.83  [93.45, 96.45] | .68  [.60, .75] |
|  | -3.66 (≥ 26) ^‡^ | 54.24  [42.37, 66.10] | | 79.48  [76.41, 82.55] | 20.12  [15.85, 24.48] | 94.81  [93.44, 96.13] | .68  [.60, .75] |

*Note.* CEBRACS = Compensatory Eating Behaviors in Response to Alcohol Consumption Scale; AUC = area under the receiver operating characteristic curve; CI = confidence interval; PPV = positive predictive value; NPV = negative predictive value; AE = Alcohol Effects subscale; BU = Bulimia subscale; DE = Dietary Restraint & Exercise subscale. Confidence intervals for sensitivity and specificity were derived using 2,000 stratified bootstrap replicates.
ᵃThe optimal logit cutoff represents the Youden index derived from the ROC analysis using CFA-weighted RSM logits. ᵇCorresponding raw score cutoff indicates the lowest integer sum-score whose RSM calibration meets or exceeds the logit threshold. ᶜPPV and NPV are adjusted to reflect the nonclinical college population CRS prevalence of 8.70%. ^†^Tier 1 cutoffs utilize a weighted Youden index optimized for case-capture sensitivity across the non-clinical college sample. ^‡^Tier 2 cutoffs utilize a standard Youden index, optimizing specificity due to the non-clinical college sample floor effect. *Sensitivity-weighted Youden index collapsed onto the same mathematical cutoff as the standard Youden index.

### **Table S6** *Three-Factor CEBRACS Hierarchical Dual-Cutoff Screening-Triage Protocol (HDSTP): Scoring and Routing Logic (n = 678)*

| **Protocol Tier^a^** | **Target Scale** | **Raw Score**  **Band^b^** | **Triage Risk**  **Level** | **Diagnostic Weight (LR⁺)^c^** | **Recommended Action** |
| --- | --- | --- | --- | --- | --- |
| **Tier 1:**  **Global**  **Status** | Composite | 21 | Low Global Risk | N/A | **Maintain annual routine monitoring only.** No further action required. Do not proceed to Tier 2. |
|  | Composite | 22–25 | Borderline Global Risk | 1.55 | **Proceed to Tier 2.** Evaluate specific subscale drivers to clarify underlying risk domains. |
|  | Composite | ≥ 26 | High Global Risk | 2.64 | **Escalate to clinical referral and proceed to Tier 2.** Initiate full diagnostic protocol and inspect the subscale profile to inform the formal diagnostic evaluation. |
| **Tier 2: Subscale Inspection** | AE Subscale | ≥ 8 | Mild Domain Risk | 2.23 | **Provide general WCD support and routine monitoring.** Provide standard self-guided WCD educational materials and maintain the standard annual global screening schedule. |
|  | DE Subscale | 9 – 13 | Moderate Domain Risk | 1.67 | **Provide targeted support and short-interval monitoring.** Provide DE-specific psychoeducation and shorten global re-screening intervals (e.g., every 3 months). |
|  | DE Subscale | ≥ 14 | High Domain Risk | 3.64 | **Escalate to clinical referral or shift to a DE-specific diagnostic focus.** For borderline global risk (22–25), escalate immediately to a clinical referral; for high global risk (≥ 26), use the DE elevation to inform the formal diagnostic evaluation. |
|  | BU Subscale | ≥ 7 | High Domain Risk | 4.61 | **Escalate to clinical referral or shift to a BU-specific diagnostic focus.** For borderline global risk (22–25), escalate immediately to a clinical referral; for high global risk (≥ 26), use the BU elevation to inform the formal diagnostic evaluation. |

*Note.* CEBRACS = Compensatory Eating Behaviors in Response to Alcohol Consumption Scale. ^a^All scales are scored simultaneously from a single screening assessment occasion. Tier 1 determines baseline global risk; Tier 2 reviews concurrent subscale scores to pinpoint domain-specific severity drivers. ^b^Raw score bands correspond to receiver operating characteristic (ROC)-derived confirmatory factor analysis (CFA)-weighted rating scale model (RSM) logit cutoffs. ^c^LR⁺ = positive likelihood ratio. LR⁺ values between 2.0 and 5.0 represent a small-to-moderate diagnostic shift requiring sequential interpretation conditional on global borderline risk status; values > 5.0 represent a robust diagnostic shift sufficient to alter a triage pathway independently. ^d^Tier 2 subscale cutoffs are actionable only if the Tier 1 composite score is ≥ 22.

### **Table S7** *CEBRACS-8 Dual-Cutoff Screening-Triage Protocol (DSTP): Scoring and Routing Logic (n = 678)*

| **Target Scale** | **Raw Score**  **Band^a^** | **Triage Risk**  **Level** | **Diagnostic Weight (LR⁺)^b^** | **Recommended Action** |
| --- | --- | --- | --- | --- |
| **CEBRACS-8^c^** | 8^d^ | Low  Standalone  Risk | N/A | **Maintain annual routine monitoring only.** No further action required. |
|  | 9 – 13 | Moderate  Standalone Risk | 1.67 | **Provide targeted support and short-interval monitoring.** Provide DE-specific psychoeducation and shorten re-screening intervals (e.g., every 3 months). |
|  | ≥ 14 | High Standalone Risk | 3.64 | **Escalate to clinical referral.** Do not administer composite items. |

*Note*. ^a^Raw score bands correspond to optimal confirmatory factor analysis (CFA)-weighted rating scale model (RSM) logit cutoffs derived from receiver operating characteristic (ROC) analyses. ^b^LR⁺ = positive likelihood ratio, indicates a shift in odds of risk status when a cutoff is met or exceeded. ^c^CEBRACS-8 = Compensatory Eating Behaviors in Response to Alcohol Consumption 8-item short-form. ^d^A raw score of 8 represents the mathematical floor of this subscale, scores < 8 are invalid.

### **Table S8** *Raw Score-to-Logit Conversion Chart for the Compensatory Eating Behaviors in Response to Alcohol Consumption Scale (CEBRACS): Native Subscale and True Score Equated Composite Measures of Weight-Conscious Drinking (WCD)*

| Scale | Raw Total Score | Raw Score Cutoff | Rasch Logit Measure | Triage Risk Level | Recommended Action |
| --- | --- | --- | --- | --- | --- |
| Composite | 21 | 21 | -7 | Low Global Risk | Maintain annual routine monitoring only. |
| Composite | 22 | 22–25 | -4.939 | Borderline Global Risk | Proceed to Tier 2 and evaluate specific subscale drivers. |
| Composite | 23 | 22–25 | -4.299 | Borderline Global Risk | Proceed to Tier 2 and evaluate specific subscale drivers. |
| Composite | 24 | 22–25 | -4.139 | Borderline Global Risk | Proceed to Tier 2 and evaluate specific subscale drivers. |
| Composite | 25 | 22–25 | -3.709 | Borderline Global Risk | Proceed to Tier 2 and evaluate specific subscale drivers. |
| Composite | 26 | ≥ 26 | -3.479 | High Global Risk | Escalate to clinical referral and proceed to Tier 2. |
| Composite | 27 | ≥ 26 | -3.445 | High Global Risk | Escalate to clinical referral and proceed to Tier 2. |
| Composite | 28 | ≥ 26 | -3.055 | High Global Risk | Escalate to clinical referral and proceed to Tier 2. |
| Composite | 29 | ≥ 26 | -2.949 | High Global Risk | Escalate to clinical referral and proceed to Tier 2. |
| Composite | 30 | ≥ 26 | -2.754 | High Global Risk | Escalate to clinical referral and proceed to Tier 2. |
| Composite | 31 | ≥ 26 | -2.545 | High Global Risk | Escalate to clinical referral and proceed to Tier 2. |
| Composite | 32 | ≥ 26 | -2.534 | High Global Risk | Escalate to clinical referral and proceed to Tier 2. |
| Composite | 33 | ≥ 26 | -2.22 | High Global Risk | Escalate to clinical referral and proceed to Tier 2. |
| Composite | 34 | ≥ 26 | -2.194 | High Global Risk | Escalate to clinical referral and proceed to Tier 2. |
| Composite | 35 | ≥ 26 | -2.19 | High Global Risk | Escalate to clinical referral and proceed to Tier 2. |
| Composite | 36 | ≥ 26 | -1.92 | High Global Risk | Escalate to clinical referral and proceed to Tier 2. |
| Composite | 37 | ≥ 26 | -1.88 | High Global Risk | Escalate to clinical referral and proceed to Tier 2. |
| Composite | 38 | ≥ 26 | -1.779 | High Global Risk | Escalate to clinical referral and proceed to Tier 2. |
| Composite | 39 | ≥ 26 | -1.694 | High Global Risk | Escalate to clinical referral and proceed to Tier 2. |
| Composite | 40 | ≥ 26 | -1.595 | High Global Risk | Escalate to clinical referral and proceed to Tier 2. |
| Composite | 41 | ≥ 26 | -1.494 | High Global Risk | Escalate to clinical referral and proceed to Tier 2. |
| Composite | 42 | ≥ 26 | -1.409 | High Global Risk | Escalate to clinical referral and proceed to Tier 2. |
| Composite | 43 | ≥ 26 | -1.324 | High Global Risk | Escalate to clinical referral and proceed to Tier 2. |
| Composite | 44 | ≥ 26 | -1.315 | High Global Risk | Escalate to clinical referral and proceed to Tier 2. |
| Composite | 45 | ≥ 26 | -1.15 | High Global Risk | Escalate to clinical referral and proceed to Tier 2. |
| Composite | 46 | ≥ 26 | -1.105 | High Global Risk | Escalate to clinical referral and proceed to Tier 2. |
| Composite | 47 | ≥ 26 | -1.069 | High Global Risk | Escalate to clinical referral and proceed to Tier 2. |
| Composite | 48 | ≥ 26 | -0.989 | High Global Risk | Escalate to clinical referral and proceed to Tier 2. |
| Composite | 49 | ≥ 26 | -0.855 | High Global Risk | Escalate to clinical referral and proceed to Tier 2. |
| Composite | 50 | ≥ 26 | -0.84 | High Global Risk | Escalate to clinical referral and proceed to Tier 2. |
| Composite | 51 | ≥ 26 | -0.829 | High Global Risk | Escalate to clinical referral and proceed to Tier 2. |
| Composite | 52 | ≥ 26 | -0.694 | High Global Risk | Escalate to clinical referral and proceed to Tier 2. |
| Composite | 53 | ≥ 26 | -0.64 | High Global Risk | Escalate to clinical referral and proceed to Tier 2. |
| Composite | 54 | ≥ 26 | -0.6 | High Global Risk | Escalate to clinical referral and proceed to Tier 2. |
| Composite | 55 | ≥ 26 | -0.55 | High Global Risk | Escalate to clinical referral and proceed to Tier 2. |
| Composite | 56 | ≥ 26 | -0.454 | High Global Risk | Escalate to clinical referral and proceed to Tier 2. |
| Composite | 57 | ≥ 26 | -0.414 | High Global Risk | Escalate to clinical referral and proceed to Tier 2. |
| Composite | 58 | ≥ 26 | -0.385 | High Global Risk | Escalate to clinical referral and proceed to Tier 2. |
| Composite | 59 | ≥ 26 | -0.289 | High Global Risk | Escalate to clinical referral and proceed to Tier 2. |
| Composite | 60 | ≥ 26 | -0.279 | High Global Risk | Escalate to clinical referral and proceed to Tier 2. |
| Composite | 61 | ≥ 26 | -0.175 | High Global Risk | Escalate to clinical referral and proceed to Tier 2. |
| Composite | 62 | ≥ 26 | -0.175 | High Global Risk | Escalate to clinical referral and proceed to Tier 2. |
| Composite | 63 | ≥ 26 | -0.14 | High Global Risk | Escalate to clinical referral and proceed to Tier 2. |
| Composite | 64 | ≥ 26 | -0.14 | High Global Risk | Escalate to clinical referral and proceed to Tier 2. |
| Composite | 65 | ≥ 26 | 0.001 | High Global Risk | Escalate to clinical referral and proceed to Tier 2. |
| Composite | 66 | ≥ 26 | 0.03 | High Global Risk | Escalate to clinical referral and proceed to Tier 2. |
| Composite | 67 | ≥ 26 | 0.03 | High Global Risk | Escalate to clinical referral and proceed to Tier 2. |
| Composite | 68 | ≥ 26 | 0.14 | High Global Risk | Escalate to clinical referral and proceed to Tier 2. |
| Composite | 69 | ≥ 26 | 0.23 | High Global Risk | Escalate to clinical referral and proceed to Tier 2. |
| Composite | 70 | ≥ 26 | 0.275 | High Global Risk | Escalate to clinical referral and proceed to Tier 2. |
| Composite | 71 | ≥ 26 | 0.28 | High Global Risk | Escalate to clinical referral and proceed to Tier 2. |
| Composite | 72 | ≥ 26 | 0.41 | High Global Risk | Escalate to clinical referral and proceed to Tier 2. |
| Composite | 73 | ≥ 26 | 0.426 | High Global Risk | Escalate to clinical referral and proceed to Tier 2. |
| Composite | 74 | ≥ 26 | 0.431 | High Global Risk | Escalate to clinical referral and proceed to Tier 2. |
| Composite | 75 | ≥ 26 | 0.556 | High Global Risk | Escalate to clinical referral and proceed to Tier 2. |
| Composite | 76 | ≥ 26 | 0.58 | High Global Risk | Escalate to clinical referral and proceed to Tier 2. |
| Composite | 77 | ≥ 26 | 0.631 | High Global Risk | Escalate to clinical referral and proceed to Tier 2. |
| Composite | 78 | ≥ 26 | 0.711 | High Global Risk | Escalate to clinical referral and proceed to Tier 2. |
| Composite | 79 | ≥ 26 | 0.74 | High Global Risk | Escalate to clinical referral and proceed to Tier 2. |
| Composite | 80 | ≥ 26 | 0.83 | High Global Risk | Escalate to clinical referral and proceed to Tier 2. |
| Composite | 81 | ≥ 26 | 0.876 | High Global Risk | Escalate to clinical referral and proceed to Tier 2. |
| Composite | 82 | ≥ 26 | 0.905 | High Global Risk | Escalate to clinical referral and proceed to Tier 2. |
| Composite | 83 | ≥ 26 | 1.035 | High Global Risk | Escalate to clinical referral and proceed to Tier 2. |
| Composite | 84 | ≥ 26 | 1.066 | High Global Risk | Escalate to clinical referral and proceed to Tier 2. |
| Composite | 85 | ≥ 26 | 1.08 | High Global Risk | Escalate to clinical referral and proceed to Tier 2. |
| Composite | 86 | ≥ 26 | 1.251 | High Global Risk | Escalate to clinical referral and proceed to Tier 2. |
| Composite | 87 | ≥ 26 | 1.271 | High Global Risk | Escalate to clinical referral and proceed to Tier 2. |
| Composite | 88 | ≥ 26 | 1.3 | High Global Risk | Escalate to clinical referral and proceed to Tier 2. |
| Composite | 89 | ≥ 26 | 1.476 | High Global Risk | Escalate to clinical referral and proceed to Tier 2. |
| Composite | 90 | ≥ 26 | 1.48 | High Global Risk | Escalate to clinical referral and proceed to Tier 2. |
| Composite | 91 | ≥ 26 | 1.611 | High Global Risk | Escalate to clinical referral and proceed to Tier 2. |
| Composite | 92 | ≥ 26 | 1.71 | High Global Risk | Escalate to clinical referral and proceed to Tier 2. |
| Composite | 93 | ≥ 26 | 1.716 | High Global Risk | Escalate to clinical referral and proceed to Tier 2. |
| Composite | 94 | ≥ 26 | 1.976 | High Global Risk | Escalate to clinical referral and proceed to Tier 2. |
| Composite | 95 | ≥ 26 | 1.986 | High Global Risk | Escalate to clinical referral and proceed to Tier 2. |
| Composite | 96 | ≥ 26 | 2.105 | High Global Risk | Escalate to clinical referral and proceed to Tier 2. |
| Composite | 97 | ≥ 26 | 2.296 | High Global Risk | Escalate to clinical referral and proceed to Tier 2. |
| Composite | 98 | ≥ 26 | 2.306 | High Global Risk | Escalate to clinical referral and proceed to Tier 2. |
| Composite | 99 | ≥ 26 | 2.705 | High Global Risk | Escalate to clinical referral and proceed to Tier 2. |
| Composite | 100 | ≥ 26 | 2.706 | High Global Risk | Escalate to clinical referral and proceed to Tier 2. |
| Composite | 101 | ≥ 26 | 2.751 | High Global Risk | Escalate to clinical referral and proceed to Tier 2. |
| Composite | 102 | ≥ 26 | 3.295 | High Global Risk | Escalate to clinical referral and proceed to Tier 2. |
| Composite | 103 | ≥ 26 | 3.316 | High Global Risk | Escalate to clinical referral and proceed to Tier 2. |
| Composite | 104 | ≥ 26 | 4.015 | High Global Risk | Escalate to clinical referral and proceed to Tier 2. |
| Composite | 105 | ≥ 26 | 4.056 | High Global Risk | Escalate to clinical referral and proceed to Tier 2. |
| AE | 7 | 7 | -5.1 | Low Domain Risk | No elevated domain risk detected. Maintain standard global tracking schedule. |
| AE | 8 | ≥ 8 | -4.34 | Mild Domain Risk | Provide general WCD support and routine monitoring. |
| AE | 9 | ≥ 8 | -3.5 | Mild Domain Risk | Provide general WCD support and routine monitoring. |
| AE | 10 | ≥ 8 | -2.95 | Mild Domain Risk | Provide general WCD support and routine monitoring. |
| AE | 11 | ≥ 8 | -2.51 | Mild Domain Risk | Provide general WCD support and routine monitoring. |
| AE | 12 | ≥ 8 | -2.14 | Mild Domain Risk | Provide general WCD support and routine monitoring. |
| AE | 13 | ≥ 8 | -1.81 | Mild Domain Risk | Provide general WCD support and routine monitoring. |
| AE | 14 | ≥ 8 | -1.51 | Mild Domain Risk | Provide general WCD support and routine monitoring. |
| AE | 15 | ≥ 8 | -1.24 | Mild Domain Risk | Provide general WCD support and routine monitoring. |
| AE | 16 | ≥ 8 | -0.97 | Mild Domain Risk | Provide general WCD support and routine monitoring. |
| AE | 17 | ≥ 8 | -0.73 | Mild Domain Risk | Provide general WCD support and routine monitoring. |
| AE | 18 | ≥ 8 | -0.49 | Mild Domain Risk | Provide general WCD support and routine monitoring. |
| AE | 19 | ≥ 8 | -0.27 | Mild Domain Risk | Provide general WCD support and routine monitoring. |
| AE | 20 | ≥ 8 | -0.06 | Mild Domain Risk | Provide general WCD support and routine monitoring. |
| AE | 21 | ≥ 8 | 0.15 | Mild Domain Risk | Provide general WCD support and routine monitoring. |
| AE | 22 | ≥ 8 | 0.35 | Mild Domain Risk | Provide general WCD support and routine monitoring. |
| AE | 23 | ≥ 8 | 0.55 | Mild Domain Risk | Provide general WCD support and routine monitoring. |
| AE | 24 | ≥ 8 | 0.75 | Mild Domain Risk | Provide general WCD support and routine monitoring. |
| AE | 25 | ≥ 8 | 0.95 | Mild Domain Risk | Provide general WCD support and routine monitoring. |
| AE | 26 | ≥ 8 | 1.15 | Mild Domain Risk | Provide general WCD support and routine monitoring. |
| AE | 27 | ≥ 8 | 1.36 | Mild Domain Risk | Provide general WCD support and routine monitoring. |
| AE | 28 | ≥ 8 | 1.58 | Mild Domain Risk | Provide general WCD support and routine monitoring. |
| AE | 29 | ≥ 8 | 1.81 | Mild Domain Risk | Provide general WCD support and routine monitoring. |
| AE | 30 | ≥ 8 | 2.06 | Mild Domain Risk | Provide general WCD support and routine monitoring. |
| AE | 31 | ≥ 8 | 2.35 | Mild Domain Risk | Provide general WCD support and routine monitoring. |
| AE | 32 | ≥ 8 | 2.7 | Mild Domain Risk | Provide general WCD support and routine monitoring. |
| AE | 33 | ≥ 8 | 3.15 | Mild Domain Risk | Provide general WCD support and routine monitoring. |
| AE | 34 | ≥ 8 | 3.88 | Mild Domain Risk | Provide general WCD support and routine monitoring. |
| AE | 35 | ≥ 8 | 4.59 | Mild Domain Risk | Provide general WCD support and routine monitoring. |
| BU | 6 | 6 | -4.37 | Low Domain Risk | No elevated domain risk detected. Maintain standard global tracking schedule. |
| BU | 7 | ≥ 7 | -3.59 | High Domain Risk | Escalate to clinical referral or shift to BU-specific diagnostic focus. |
| BU | 8 | ≥ 7 | -2.73 | High Domain Risk | Escalate to clinical referral or shift to BU-specific diagnostic focus. |
| BU | 9 | ≥ 7 | -2.14 | High Domain Risk | Escalate to clinical referral or shift to BU-specific diagnostic focus. |
| BU | 10 | ≥ 7 | -1.66 | High Domain Risk | Escalate to clinical referral or shift to BU-specific diagnostic focus. |
| BU | 11 | ≥ 7 | -1.26 | High Domain Risk | Escalate to clinical referral or shift to BU-specific diagnostic focus. |
| BU | 12 | ≥ 7 | -0.92 | High Domain Risk | Escalate to clinical referral or shift to BU-specific diagnostic focus. |
| BU | 13 | ≥ 7 | -0.65 | High Domain Risk | Escalate to clinical referral or shift to BU-specific diagnostic focus. |
| BU | 14 | ≥ 7 | -0.42 | High Domain Risk | Escalate to clinical referral or shift to BU-specific diagnostic focus. |
| BU | 15 | ≥ 7 | -0.22 | High Domain Risk | Escalate to clinical referral or shift to BU-specific diagnostic focus. |
| BU | 16 | ≥ 7 | -0.05 | High Domain Risk | Escalate to clinical referral or shift to BU-specific diagnostic focus. |
| BU | 17 | ≥ 7 | 0.11 | High Domain Risk | Escalate to clinical referral or shift to BU-specific diagnostic focus. |
| BU | 18 | ≥ 7 | 0.25 | High Domain Risk | Escalate to clinical referral or shift to BU-specific diagnostic focus. |
| BU | 19 | ≥ 7 | 0.39 | High Domain Risk | Escalate to clinical referral or shift to BU-specific diagnostic focus. |
| BU | 20 | ≥ 7 | 0.53 | High Domain Risk | Escalate to clinical referral or shift to BU-specific diagnostic focus. |
| BU | 21 | ≥ 7 | 0.66 | High Domain Risk | Escalate to clinical referral or shift to BU-specific diagnostic focus. |
| BU | 22 | ≥ 7 | 0.8 | High Domain Risk | Escalate to clinical referral or shift to BU-specific diagnostic focus. |
| BU | 23 | ≥ 7 | 0.95 | High Domain Risk | Escalate to clinical referral or shift to BU-specific diagnostic focus. |
| BU | 24 | ≥ 7 | 1.11 | High Domain Risk | Escalate to clinical referral or shift to BU-specific diagnostic focus. |
| BU | 25 | ≥ 7 | 1.28 | High Domain Risk | Escalate to clinical referral or shift to BU-specific diagnostic focus. |
| BU | 26 | ≥ 7 | 1.49 | High Domain Risk | Escalate to clinical referral or shift to BU-specific diagnostic focus. |
| BU | 27 | ≥ 7 | 1.75 | High Domain Risk | Escalate to clinical referral or shift to BU-specific diagnostic focus. |
| BU | 28 | ≥ 7 | 2.11 | High Domain Risk | Escalate to clinical referral or shift to BU-specific diagnostic focus. |
| BU | 29 | ≥ 7 | 2.74 | High Domain Risk | Escalate to clinical referral or shift to BU-specific diagnostic focus. |
| BU | 30 | ≥ 7 | 3.4 | High Domain Risk | Escalate to clinical referral or shift to BU-specific diagnostic focus. |
| DE | 8 | 8 | -4.04 | Low Domain Risk | No elevated domain risk detected. Maintain standard global tracking schedule. |
| DE | 9 | 9–13 | -3.38 | Moderate Domain Risk | Provide DE-specific support and short-interval monitoring. |
| DE | 10 | 9–13 | -2.73 | Moderate Domain Risk | Provide DE-specific support and short-interval monitoring. |
| DE | 11 | 9–13 | -2.34 | Moderate Domain Risk | Provide DE-specific support and short-interval monitoring. |
| DE | 12 | 9–13 | -2.04 | Moderate Domain Risk | Provide DE-specific support and short-interval monitoring. |
| DE | 13 | 9–13 | -1.8 | Moderate Domain Risk | Provide DE-specific support and short-interval monitoring. |
| DE | 14 | ≥ 14 | -1.59 | High Domain Risk | Escalate to clinical referral or shift to DE-specific diagnostic focus. |
| DE | 15 | ≥ 14 | -1.4 | High Domain Risk | Escalate to clinical referral or shift to DE-specific diagnostic focus. |
| DE | 16 | ≥ 14 | -1.23 | High Domain Risk | Escalate to clinical referral or shift to DE-specific diagnostic focus. |
| DE | 17 | ≥ 14 | -1.07 | High Domain Risk | Escalate to clinical referral or shift to DE-specific diagnostic focus. |
| DE | 18 | ≥ 14 | -0.91 | High Domain Risk | Escalate to clinical referral or shift to DE-specific diagnostic focus. |
| DE | 19 | ≥ 14 | -0.77 | High Domain Risk | Escalate to clinical referral or shift to DE-specific diagnostic focus. |
| DE | 20 | ≥ 14 | -0.62 | High Domain Risk | Escalate to clinical referral or shift to DE-specific diagnostic focus. |
| DE | 21 | ≥ 14 | -0.48 | High Domain Risk | Escalate to clinical referral or shift to DE-specific diagnostic focus. |
| DE | 22 | ≥ 14 | -0.35 | High Domain Risk | Escalate to clinical referral or shift to DE-specific diagnostic focus. |
| DE | 23 | ≥ 14 | -0.21 | High Domain Risk | Escalate to clinical referral or shift to DE-specific diagnostic focus. |
| DE | 24 | ≥ 14 | -0.07 | High Domain Risk | Escalate to clinical referral or shift to DE-specific diagnostic focus. |
| DE | 25 | ≥ 14 | 0.07 | High Domain Risk | Escalate to clinical referral or shift to DE-specific diagnostic focus. |
| DE | 26 | ≥ 14 | 0.21 | High Domain Risk | Escalate to clinical referral or shift to DE-specific diagnostic focus. |
| DE | 27 | ≥ 14 | 0.35 | High Domain Risk | Escalate to clinical referral or shift to DE-specific diagnostic focus. |
| DE | 28 | ≥ 14 | 0.5 | High Domain Risk | Escalate to clinical referral or shift to DE-specific diagnostic focus. |
| DE | 29 | ≥ 14 | 0.66 | High Domain Risk | Escalate to clinical referral or shift to DE-specific diagnostic focus. |
| DE | 30 | ≥ 14 | 0.82 | High Domain Risk | Escalate to clinical referral or shift to DE-specific diagnostic focus. |
| DE | 31 | ≥ 14 | 0.99 | High Domain Risk | Escalate to clinical referral or shift to DE-specific diagnostic focus. |
| DE | 32 | ≥ 14 | 1.17 | High Domain Risk | Escalate to clinical referral or shift to DE-specific diagnostic focus. |
| DE | 33 | ≥ 14 | 1.37 | High Domain Risk | Escalate to clinical referral or shift to DE-specific diagnostic focus. |
| DE | 34 | ≥ 14 | 1.59 | High Domain Risk | Escalate to clinical referral or shift to DE-specific diagnostic focus. |
| DE | 35 | ≥ 14 | 1.83 | High Domain Risk | Escalate to clinical referral or shift to DE-specific diagnostic focus. |
| DE | 36 | ≥ 14 | 2.12 | High Domain Risk | Escalate to clinical referral or shift to DE-specific diagnostic focus. |
| DE | 37 | ≥ 14 | 2.47 | High Domain Risk | Escalate to clinical referral or shift to DE-specific diagnostic focus. |
| DE | 38 | ≥ 14 | 2.94 | High Domain Risk | Escalate to clinical referral or shift to DE-specific diagnostic focus. |
| DE | 39 | ≥ 14 | 3.69 | High Domain Risk | Escalate to clinical referral or shift to DE-specific diagnostic focus. |
| DE | 40 | ≥ 14 | 4.42 | High Domain Risk | Escalate to clinical referral or shift to DE-specific diagnostic focus. |

*Note.* AE = Alcohol Effects subscale; BU = Bulimia subscale; DE = Dietary Restraint and Exercise subscale. This conversion chart establishes the invariant mapping between raw sum-scores and interval-scaled, weight-conscious drinking **(**WCD)-severity logits. Subscales retain native Rasch rating scale model (RSM) values, while composite conversions were derived via Rasch true score equating (TSE) grid inversion, anchored to the DE subscale baseline. Extreme composite endpoints incorporate ±0.25 adjustments to mitigate asymptotic mapping to infinity, rendering traceable logit scores across the screening instrument. Raw score cutoffs correspond to optimal confirmatory factor analysis (CFA)-weighted RSM logit thresholds derived from receiver operating characteristic (ROC) analyses. Conversion chart logits map classification thresholds onto the baseline conversion scale, whereas ROC threshold logits reported in-text represent sample-specific latent estimates from the optimization phase. This table serves as the technical reference key required for automated screening scoring rules and advanced statistical research.

### **Table S9** *CEBRACS Subscale Intersection Triage Protocol: Borderline Global Risk for Weight-Conscious Drinking (Raw Scores 22–25)*

| **Subscale Intersection Identifier** | **Intersection Condition** | **Intersection Type** | **Compounded Diagnostic Weight (LR^+^)** | **Triage Risk**  **Level** |  | **Recommended Action** |
| --- | --- | --- | --- | --- | --- | --- |
| BINT-01 | AE ≥ 8 AND BU ≥ 7 | Dual | 15.93 | Priority High Domain Risk |  | Expedite clinical referral with AE- & BU-specific diagnostic focus.* |
| BINT-02 | AE ≥ 8 AND DE 9-13 AND BU ≥ 7 | Triple | 26.61 | Priority High Domain Risk |  | Expedite clinical referral with comprehensive diagnostic focus.* |
| BINT-03 | AE ≥ 8 AND DE 9-13 | Dual | 5.77 | High Domain Risk |  | Escalate to clinical referral with AE & DE-specific diagnostic focus. |
| BINT-04 | AE ≥ 8 AND DE ≥ 14 AND BU ≥ 7 | Triple | 58.00 | Priority High Domain Risk |  | Expedite clinical referral with comprehensive diagnostic focus.* |
| BINT-05 | AE ≥ 8 AND DE ≥ 14 | Dual | 12.58 | Priority High Domain Risk |  | Expedite clinical referral with AE- & DE-specific diagnostic focus.* |
| BINT-06 | AE ≥ 8 | Single | 3.46 | Mild Domain Risk |  | Provide general WCD support and routine monitoring. |
| BINT-07 | BU ≥ 7 | Single | 7.15 | High Domain Risk |  | Escalate to clinical referral with BU-specific diagnostic focus. |
| BINT-08 | DE 9-13 AND BU ≥ 7 | Dual | 11.93 | Priority High Domain Risk |  | Expedite clinical referral with DE- & BU-specific diagnostic focus.* |
| BINT-09 | DE 9-13 | Single | 2.59 | Moderate Domain Risk |  | Provide DE-specific support and short-interval monitoring. |
| BINT-10 | DE ≥ 14 AND BU ≥ 7 | Dual | 26.01 | Priority High Domain Risk |  | Expedite clinical referral with DE- & BU-specific diagnostic focus.* |
| BINT-11 | DE ≥ 14 | Single | 5.64 | High Domain Risk |  | Escalate to clinical referral with DE-specific diagnostic focus. |

*Note.* CEBRACS = Compensatory Eating Behaviors in Response to Alcohol Consumption Scale*.* This matrix applies exclusively to composite scores of 22–25. The 11 configurations displayed represent the mutually exclusive subscale elevation intersections possible within this scoring range. This triage framework is operationalized via compounded positive likelihood ratio (LR^+^) benchmarking. Standard high domain risk is achieved when a subscale intersection clears a baseline referral benchmark of compounded LR^+^ ≥ 5.0, while priority high domain risk is reserved for subscale intersections that meet or exceed a secondary milestone of compounded LR^+^ ≥ 10.0. Compounded LR^+^ values represent the product of the composite high global risk LR^+^ and all concurrently active subscale threshold LRs^+^, mapping the joint post-test probability shift. *The "expedite" action replaces "escalate" exclusively for the priority high domain risk triage level with an LR^+^ ≥ 10.0, accelerating triage processing to account for the heightened risk associated with subscale profiles exceeding this secondary threshold.

### **Table S10** *CEBRACS Subscale Intersection Triage Protocol: High Global Risk for Weight-Conscious Drinking (Raw Scores* ≥ *26)*

| **Subscale Intersection Identifier** | **Intersection Condition** | **Intersection Type** | **Compounded Diagnostic Weight (LR^+^)** | **Triage Risk**  **Level** |  | **Recommended Action** |
| --- | --- | --- | --- | --- | --- | --- |
| HINT-01 | AE ≥ 8 AND BU ≥ 7 | Dual | 27.14 | Priority High Global Risk |  | Expedite clinical referral with AE- & BU-specific diagnostic focus.* |
| HINT-02 | AE ≥ 8 AND DE 9-13 AND BU ≥ 7 | Triple | 45.32 | Priority High Global Risk |  | Expedite clinical referral with comprehensive diagnostic focus.* |
| HINT-03 | AE ≥ 8 AND DE 9-13 | Dual | 9.83 | High Global Risk |  | Escalate to clinical referral with AE & DE-specific diagnostic focus. |
| HINT-04 | AE ≥ 8 AND DE ≥ 14 AND BU ≥ 7 | Triple | 98.79 | Priority High Global Risk |  | Expedite clinical referral with comprehensive diagnostic focus.* |
| HINT-05 | AE ≥ 8 AND DE ≥ 14 | Dual | 21.43 | Priority High Global Risk |  | Expedite clinical referral with AE- & DE-specific diagnostic focus.* |
| HINT-06 | AE ≥ 8 | Single | 5.89 | High Global Risk |  | Escalate to clinical referral with AE-specific diagnostic focus. |
| HINT-07 | BU ≥ 7 | Single | 12.17 | Priority High Global Risk |  | Expedite clinical referral with BU-specific diagnostic focus.* |
| HINT-08 | DE 9-13 AND BU ≥ 7 | Dual | 20.32 | Priority High Global Risk |  | Expedite clinical referral with DE- & BU-specific diagnostic focus.* |
| HINT-09 | DE 9-13 | Single | 4.41 | Baseline High Global Risk^a^ |  | Escalate to clinical referral with baseline DE-specific diagnostic focus. |
| HINT-10 | DE ≥ 14 AND BU ≥ 7 | Dual | 44.30 | Priority High Global Risk |  | Expedite clinical referral with DE- & BU-specific diagnostic focus.* |
| HINT-11 | DE ≥ 14 | Single | 9.61 | High Global Risk |  | Escalate to clinical referral with advanced DE-specific diagnostic focus. |

*Note.* CEBRACS = Compensatory Eating Behaviors in Response to Alcohol Consumption Scale*.* This matrix applies exclusively to composite scores ≥ 26. The 11 configurations displayed represent the mutually exclusive subscale elevation intersections possible within this scoring range. This triage framework is operationalized via compounded positive likelihood ratio (LR^+^) benchmarking. Standard high domain risk is achieved when a subscale intersection clears a baseline referral benchmark of compounded LR^+^ ≥ 5.0, while priority high domain risk is reserved for subscale intersections that meet or exceed a secondary milestone of compounded LR^+^ ≥ 10.0. Compounded LR^+^ values represent the product of the composite high global risk LR^+^ and all concurrently active subscale threshold LRs^+^, mapping the joint post-test probability shift. *The "expedite" action replaces "escalate" exclusively for the priority high domain risk triage level with an LR^+^ ≥ 10.0, accelerating triage processing to account for the heightened risk associated with subscale profiles exceeding this secondary threshold. ^a^Baseline high global risk captures cases where the composite threshold is met (≥ 26), mandating clinical referral to preserve screening sensitivity, despite the compounded moderate DE intersection (LR⁺ 4.41) falling below the framework’s operational 5.0 benchmark.

### **Table S11** *Raw Score-to-Logit Conversion Chart for the Compensatory Eating Behaviors in Response to Alcohol Consumption Scale-Short-Form (CEBRACS-8): Native Subscale Measure of Weight-Conscious Drinking (WCD)*

| Scale | Raw Total Score | Raw Score Cutoff | Rasch Logit Measure | Triage Risk Level | Recommended Action |
| --- | --- | --- | --- | --- | --- |
| CEBRACS-8 | 8 | 8 | -4.04 | Low Standalone Risk | Maintain annual routine monitoring only. No further action required. |
| CEBRACS-8 | 9 | 9–13 | -3.38 | Moderate Standalone Risk | Provide DE-specific support and short-interval monitoring. |
| CEBRACS-8 | 10 | 9–13 | -2.73 | Moderate Standalone Risk | Provide DE-specific support and short-interval monitoring. |
| CEBRACS-8 | 11 | 9–13 | -2.34 | Moderate Standalone Risk | Provide DE-specific support and short-interval monitoring. |
| CEBRACS-8 | 12 | 9–13 | -2.04 | Moderate Standalone Risk | Provide DE-specific support and short-interval monitoring. |
| CEBRACS-8 | 13 | 9–13 | -1.8 | Moderate Standalone Risk | Provide DE-specific support and short-interval monitoring. |
| CEBRACS-8 | 14 | ≥ 14 | -1.59 | High Standalone Risk | Escalate to clinical referral. Do not administer composite items. |
| CEBRACS-8 | 15 | ≥ 14 | -1.4 | High Standalone Risk | Escalate to clinical referral. Do not administer composite items. |
| CEBRACS-8 | 16 | ≥ 14 | -1.23 | High Standalone Risk | Escalate to clinical referral. Do not administer composite items. |
| CEBRACS-8 | 17 | ≥ 14 | -1.07 | High Standalone Risk | Escalate to clinical referral. Do not administer composite items. |
| CEBRACS-8 | 18 | ≥ 14 | -0.91 | High Standalone Risk | Escalate to clinical referral. Do not administer composite items. |
| CEBRACS-8 | 19 | ≥ 14 | -0.77 | High Standalone Risk | Escalate to clinical referral. Do not administer composite items. |
| CEBRACS-8 | 20 | ≥ 14 | -0.62 | High Standalone Risk | Escalate to clinical referral. Do not administer composite items. |
| CEBRACS-8 | 21 | ≥ 14 | -0.48 | High Standalone Risk | Escalate to clinical referral. Do not administer composite items. |
| CEBRACS-8 | 22 | ≥ 14 | -0.35 | High Standalone Risk | Escalate to clinical referral. Do not administer composite items. |
| CEBRACS-8 | 23 | ≥ 14 | -0.21 | High Standalone Risk | Escalate to clinical referral. Do not administer composite items. |
| CEBRACS-8 | 24 | ≥ 14 | -0.07 | High Standalone Risk | Escalate to clinical referral. Do not administer composite items. |
| CEBRACS-8 | 25 | ≥ 14 | 0.07 | High Standalone Risk | Escalate to clinical referral. Do not administer composite items. |
| CEBRACS-8 | 26 | ≥ 14 | 0.21 | High Standalone Risk | Escalate to clinical referral. Do not administer composite items. |
| CEBRACS-8 | 27 | ≥ 14 | 0.35 | High Standalone Risk | Escalate to clinical referral. Do not administer composite items. |
| CEBRACS-8 | 28 | ≥ 14 | 0.5 | High Standalone Risk | Escalate to clinical referral. Do not administer composite items. |
| CEBRACS-8 | 29 | ≥ 14 | 0.66 | High Standalone Risk | Escalate to clinical referral. Do not administer composite items. |
| CEBRACS-8 | 30 | ≥ 14 | 0.82 | High Standalone Risk | Escalate to clinical referral. Do not administer composite items. |
| CEBRACS-8 | 31 | ≥ 14 | 0.99 | High Standalone Risk | Escalate to clinical referral. Do not administer composite items. |
| CEBRACS-8 | 32 | ≥ 14 | 1.17 | High Standalone Risk | Escalate to clinical referral. Do not administer composite items. |
| CEBRACS-8 | 33 | ≥ 14 | 1.37 | High Standalone Risk | Escalate to clinical referral. Do not administer composite items. |
| CEBRACS-8 | 34 | ≥ 14 | 1.59 | High Standalone Risk | Escalate to clinical referral. Do not administer composite items. |
| CEBRACS-8 | 35 | ≥ 14 | 1.83 | High Standalone Risk | Escalate to clinical referral. Do not administer composite items. |
| CEBRACS-8 | 36 | ≥ 14 | 2.12 | High Standalone Risk | Escalate to clinical referral. Do not administer composite items. |
| CEBRACS-8 | 37 | ≥ 14 | 2.47 | High Standalone Risk | Escalate to clinical referral. Do not administer composite items. |
| CEBRACS-8 | 38 | ≥ 14 | 2.94 | High Standalone Risk | Escalate to clinical referral. Do not administer composite items. |
| CEBRACS-8 | 39 | ≥ 14 | 3.69 | High Standalone Risk | Escalate to clinical referral. Do not administer composite items. |
| CEBRACS-8 | 40 | ≥ 14 | 4.42 | High Standalone Risk | Escalate to clinical referral. Do not administer composite items. |

*Note.* This conversion chart establishes the invariant mapping between raw sum-scores and interval-scaled, Dietary Restraint and Exercise (DE)-severity logits, serving as a validated short form proxy for global weight-conscious drinking **(**WCD) tracking. Raw score cutoffs correspond to optimal confirmatory factor analysis (CFA)-weighted RSM logit cutoffs derived from receiver operating characteristic (ROC) analyses. Underlying logit scores were estimated using a Rasch Rating Scale Model (RSM) calibration via Joint Maximum Likelihood Estimation (JMLE). This table serves as the technical reference key required for automated screening scoring rules and advanced statistical research.

### **Table S12** *Overall and Gender-Stratified CRS Prevalence, Three-Factor CEBRACS Cutoff Positivity Rates, and Chi-Square Significance Testing*

| **Scale Cutoff** | **Overall**  **(*n* = 678)**  ***n* (%)** | **Male**  **(*n* = 240)**  ***n* (%)** | **Female**  **(*n* = 438)**  ***n* (%)** | **Unadjusted^a^ p** | **FDR^b^ adjusted p** |
| --- | --- | --- | --- | --- | --- |
| CRS Prevalence^c^ | 59 (8.7) | 8 (3.3) | 51 (11.6) | < .001 | <.01 |
| Composite (Borderline) 22-25 | 152 (22.4) | 66 (27.5) | 86 (19.6) | .02 | .09 |
| Composite (High) ≥ 26 | 157 (23.2) | 49 (20.4) | 108 (24.7) | .25 | .35 |
| AE (Mild) ≥ 8 | 154 (22.7) | 53 (22.1) | 101 (23.1) | .85 | .85 |
| DE (Moderate) 9-13 | 175 (25.8) | 69 (28.8) | 106 (24.2) | .23 | .35 |
| DE (High) ≥ 14 | 101 (14.9) | 31 (12.9) | 70 (16.0) | .34 | .39 |
| BU (High) ≥ 7 | 34 (5.0) | 8 (3.3) | 26 (5.9) | .19 | .35 |

*Note.* Group-specific denominators were used for gender subgroup percentages. Complete case data sample size is *n* = 678. CEBRACS = Compensatory Eating Behaviors in Response to Alcohol Consumption Scale; AE = Alcohol Effects subscale; DE = Dietary Restraint & Exercise subscale; BU = Bulimia subscale. ^a^All significance metrics evaluate gender differences using Pearson's chi-square tests of independence. ^b^To control for the family-wise error rate across multiple comparisons, adjusted p-values were calculated using the Benjamini–Hochberg false discovery rate (FDR) procedure. Significance was defined at an alpha level of .05. ^c^Composite reference standard (CRS) prevalence is based on the joint risk of the EAT-26 and college-optimized AUDIT-C.

### **Table S13** *Hierarchical Logistic Regression Predicting CRS Risk Using CEBRACS-8 (n = 678)*

| **Predictor** | ***B*** | ***SE*** | **Wald *z*** | ***p*** | **OR [95% CI]** |
| --- | --- | --- | --- | --- | --- |
| Step 1: Baseline Model |  |  |  |  |  |
| Intercept | -3.37 | 0.36 | -9.36 | < .001 | 0.03 [0.02, 0.07] |
| Gender | 1.34 | 0.39 | 3.44 | < .001 | 3.82 [1.78, 8.20] |
| Step 2: Incremental Model |  |  |  |  |  |
| Intercept | -5.05 | 0.50 | -10.07 | < .001 | 0.01 [0.00, 0.02] |
| Gender | 1.42 | 0.41 | 3.48 | < .001 | 4.14 [1.86, 9.22] |
| CEBRACS-8 Total | 0.14 | 0.02 | 5.92 | < .001 | 1.15 [1.10, 1.21] |

*Note.* CRS = composite reference standard; CEBRACS-8 = Compensatory Eating Behaviors in Response to Alcohol Consumption 8-item short-form; *B* = unstandardized log-odds regression coefficient; *SE* = standard error; OR = odds ratio; CI = confidence interval.

Step 1: Nagelkerke 𝑅^2^ =

.051. Step 2: Nagelkerke 𝑅^2^ = .156 (Δ𝑅^2^ =

.106, Δ 𝜒2

[

1] = 33.53, 

𝑝 < .001).

### **Table S14** *CEBRACS-8 Item Parameter Estimates and Temporal-Progressive Administrative Sequencing (TPAS)*

| **Temporal Phase** | **Administrative Item Sequence** | **Item Identifier and Behavior Description** | **Measure (*δ*)** | **Standard Error (*SE*)** |
| --- | --- | --- | --- | --- |
| **Pre-Drinking** | 1 | Item 2: Exercising | -1.03 | 0.07 |
|  | 2 | Item 4: Skipped meal(s) | .51 | 0.10 |
| **Intra-Drinking** | 3 | Item 11: Drinking low-caloric alcoholic drinks | -.45 | 0.08 |
|  | 4 | Item 10: Eating low-calorie foods | .19 | 0.09 |
| **Post-Drinking** | 5 | Item 18: Exercising | -1.27 | 0.06 |
|  | 6 | Item 16: Eating low-calorie foods during meal(s) | -.14 | 0.08 |
|  | 7 | Item 20: Eating less during meal(s) | .39 | 0.10 |
|  | 8 | Item 21: Skipped entire day or more of eating | 1.80 | 0.18 |

*Note.* *N* = 750. CEBRACS-8 = Compensatory Eating Behaviors in Response to Alcohol Consumption 8-item short-form. *δ* = rating scale model item difficulty parameter expressed in logits. Items within each temporal phase are arranged in ascending order of item difficulty to optimize localized test information.
